# Non-invasive ultrasound modulation of the somato-cognitive action network reduces chronic pain

**DOI:** 10.64898/2026.12.05.26369693

**Authors:** Grace Attalla, Julian S. B. Ramirez, Ehsan Dadgar-Kiani, Kimberly Weldon, Tariq Hattab, Kevin Caulfield, Michael U. Antonucci, Lisa McTeague, Alexandra Brevde, Andrew Strohman, Wynn Legon, Kristy Meads, Rajiv Mahadevan, Ketan Patel, Rahel Nardos, Evan Gordon, Alexander Herman, David Darrow, Oscar Miranda-Dominguez, Erendiz Tarakci, Andrew Krystal, Joline Fan, Leo Sugrue, Steven M. Nelson, Prasad Shirvalkar, Nico U.F. Dosenbach, Damien A. Fair, Keith R. Murphy

## Abstract

While somatosensory brain areas have served as canonical pain neuromodulation targets, recent findings have implicated the somato-cognitive action network (SCAN) within the primary motor cortex and the interconnected centromedian thalamic nucleus (CM) as a central circuit for action-related pain regulation. Using low intensity focused ultrasound (LIFU) and precision functional mapping (PFM), we targeted the SCAN-defined CM, which produced significantly faster and greater reduction in chronic pain intensity than stimulation of the ventroposterolateral (VPL) nucleus (n = 29). Benefits were relatively greater for nociceptive pain and shorter chronic pain duration (<25 years). Electroencephalography after CM stimulation revealed decreased frontal delta power serving as a potential biomarker of CM engagement. fMRI precision functional mapping demonstrated that pain relief closely tracked network-level changes, including reversible increases in CM connectivity to inter-effector SCAN regions. LIFU of the thalamus’ CM nucleus reduced chronic pain for up to four days, likely mediated by SCAN, providing new functionally defined targets for neuromodulation pain therapies.

**One Sentence Summary:** Focused ultrasound modulation of the CM results in multi-day relief from chronic pain, likely by strengthening its functional connectivity to the somato-cognitive action network (SCAN).

## Introduction

Chronic pain is among the most prevalent and disabling conditions worldwide. Existing pharmacological treatments, including opioids, exert diffuse brain-wide effects that extend far beyond pain-relevant circuits and are associated with dependence, adverse side effects, and poor long-term outcomes^1–3^. The SCAN was recently identified as a network of whole-body action control, interleaved between the effector-specific motor regions of the classical homunculus^4^. Cortical SCAN regions are connected to thalamic nuclei, most strongly to the CM (**Fig. 1a, b**)^4^. Rather than controlling specific body parts, SCAN is thought to integrate internal state, context, and ongoing action demands. Given that pain is the most salient feedback signal about our actions, SCAN is thought to be important for modulating pain in the service of action. SCAN and its functional connectivity to CM are therefore theorized to constitute a key substrate for the neuromodulation of pain^5^.

**Figure 1.**
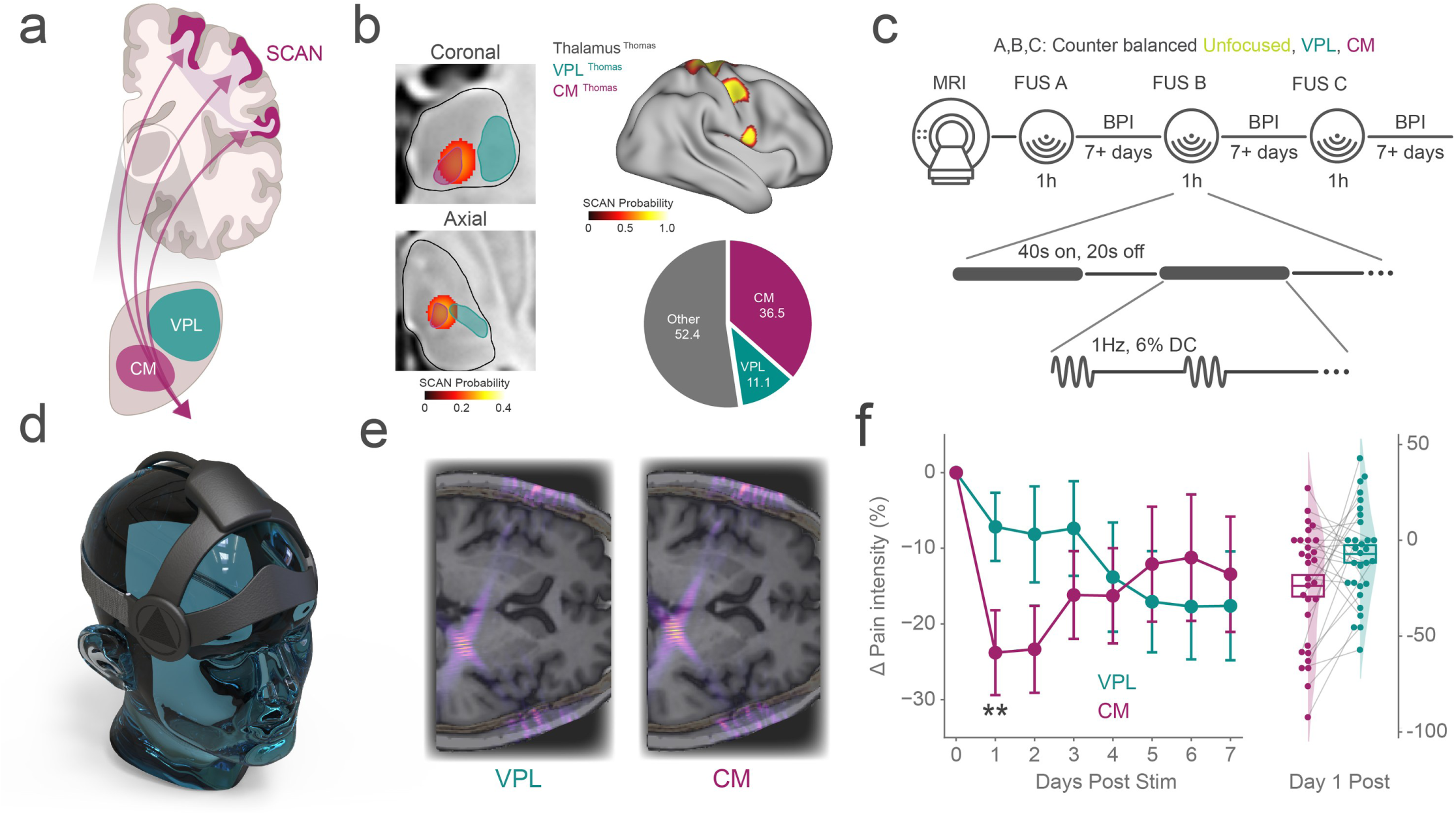
Focused ultrasound modulation of the SCAN network CM node decreases chronic pain. a) The immediately adjacent CM and VPL are differentiated in thalamic space by SCAN network connectivity. **b**) Functional SCAN-network connectivity probability across participants^9^ is concentrated in the anatomically defined CM^10^, not the adjacent VPL. **c)** Within-participant crossover study design. **d**) Rendering of the wearable focused ultrasound device. **e**) Simulated intensity FUS crossbeam overlaid on axial cross-section of T1-weighted MRI for CM and VPL stimulation. **f**) Mean pain intensity (% change from pre-stimulation baseline) across post-stimulation days 1–7 for CM and VPL stimulation (n = 33 participants contributing at least one active arm: 30 CM, 32 VPL, of whom 29 contributed both); individual-participant distributions are shown for day 1. Differences were estimated with a linear mixed-effects model with day as a continuous variable (fixed effects: treatment, day, treatment × day, treatment order; random intercept for subject). CM versus VPL: −13% at day 1 (**p = 0.009); treatment × day interaction, +4% per day (\*\**p* = 0.004).

In this within-participant crossover clinical trial, we leveraged our ability to dynamically steer low intensity focused ultrasound (LIFU) to compare stimulation of two distinct thalamic targets in patients with chronic pain: the centromedian nucleus (CM) functionally defined by its connectivity to SCAN and the ventroposterolateral nucleus (VPL), a classical atlas-based somatosensory pain target with historically inconsistent therapeutic efficacy^6,7^. An unfocused ultrasound condition was included as a control while preserving similar peripheral ultrasound exposure. We assessed changes in pain over the week following stimulation and, in a responder substudy, used EEG and longitudinal resting-state fMRI to examine potential electrophysiological and network-level signatures of CM modulation.

## Results

We recruited 33 participants with self-reported chronic pain and a numerical rating scale (NRS) pain intensity score of ≥ 3 for at least 3 months. Prior to the study, participants were informed that each session would entail a different active LIFU stimulation protocol of unknown efficacy. Using a wearable ultrasound device consisting of two 3D calibrated ultrasound arrays^8^ positioned over the temporal windows, 29/33 participants received 1 Hz CM, VPL, and unfocused stimulation in a within-participant single-blind design, counterbalanced across separate visits, all of which delivered an equivalent dose (**Fig. 1c-e**). Device drive parameters and total ultrasound delivery were held constant across conditions to minimize dosing and peripheral sensory differences. Under these matched drive conditions, simulations indicated that target peak pressure was modestly lower for VPL than CM (−7.2%; Supplemental Table 1), reflecting target- and anatomy-dependent differences in acoustic transmission. This difference did not account for the target differences as adjusting for simulated target pressure left the day-1 CM−VPL difference essentially unchanged (−12.4% vs −13.1%, p = 0.015), and participants’ pressure deficit did not predict their CM−VPL difference (r = 0.18, p = 0.34; Supplemental Methods). 4/33 participants dropped out of the study after completing 1-2 stimulation sessions; 1 due to complete resolution of pain following CM stimulation, 1 due to an undisclosed surgery, and 2 due to disinterest in continuing following non-serious adverse events (Supplemental Fig. 1).

Each counterbalanced visit included 1 hour of stimulation (CM, VPL, or unfocused) at 6% duty cycle, 1 Hz pulse repetition frequency with 40:20 sec on-off pulse trains repeating for 30 minutes per hemisphere, with a minimum 7-day washout between sessions. The stimulation protocol was derived from previous studies of the CM^11,12^ and is within the ITRUSST LIFU safety and practical guidelines^13^. The CM was targeted by either a probabilistic SCAN network location using the MIDB atlas^9^ (n = 27) or based on personalized precision functional mapping of an individual’s own medial thalamus SCAN node (n = 6) when sufficient imaging data were available. The VPL was anatomically mapped using previously established MNI coordinates^14^. CM and VPL targets were separated by a Euclidean distance of 9.3 ± 1.9 mm (mean ± SD; 10.6 ± 1.3 mm left, 7.9 ± 1.2 mm right; n = 30). For the unfocused stimulation condition, element delays were randomized, which closely approximates the near-field pressure distributions of the active treatments while eliminating the high pressure at the focal target^15^.

In-session effects were assessed immediately after the 1-hour stimulation. Participants’ ratings of stimulus loudness and of any sensation felt during stimulation were statistically indistinguishable across targets and the unfocused condition (Supplemental Fig. 2b), and the change in visual analog scale (VAS) pain intensity rated immediately at the end of the session did not differ between either active target and unfocused stimulation (Supplemental Fig. 2c). LIFU effects were assessed from daily at-home pain numerical rating scale (NRS) ratings over the seven days after each session. For each condition and day, we tested whether pain differed from its pre-stimulation baseline, using linear mixed-effects models with a random intercept per participant and adjustment for session order. Both thalamic targets significantly reduced pain from baseline, whereas unfocused stimulation did not (Supplemental Fig. 2d). Comparing targets, CM relieved pain earlier (days 1–4; day 1, −24%, FDR p = 0.001) with VPL relief arising later (days 5–7; day 7, −18%, FDR p = 0.019), with every significant day surviving false-discovery-rate correction. Compared directly with unfocused stimulation, CM reduced pain more on day 1 (−20%, p = 0.008) and over the week as a whole (day-averaged −7%, 95% CI −13 to −2, p = 0.013). VPL also reduced pain more than unfocused over the week (−6%, 95% CI −12 to −0.2, p = 0.041), with its largest daily difference at day 7 (−16%, p = 0.051). No serious adverse events were reported. To confirm safety of thalamic stimulation, MR scans for detecting inflammation, structural damage and micro-hemorrhage were performed pre and post CM stimulation in three individuals with chronic pain at an independent study site. Review of these scans by a neuroradiologist found no evidence of these findings or other pre- vs post-intervention changes (Supplemental Fig. 3).

We next compared the two targets directly and examined how pain mechanism and duration shaped responsiveness; these analyses report nominal p-values, as is appropriate for exploratory analyses^16^. CM acted faster than VPL with CM’s maximal advantage on day 1 (−13%, p = 0.009) and a steady decline across the week (Treatment × Day, +4% per day, p = 0.004; **Fig. 1f**). Participants were classified by a pre-specified rule from blinded expert assignment of the primary ICD-10 code (Supplemental Methods, Supplemental Table 2), consistent with the IASP mechanistic taxonomy^17,18^. Musculoskeletal M-chapter codes were classified as nociceptive, except fibromyalgia (M79.7, nociplastic) and radiculopathy (M54.1, neuropathic), and nociceptive pain was further divided into appendicular/joint and spinal/axial (Supplemental Fig. 4a). Nociceptive pain responded to CM for up to 3 days (day 2, −36% from pre-stimulation baseline, FDR p = 0.003; n = 16 of 18 nociceptive participants; Supplemental Fig. 4a), and responded more strongly than non-nociceptive pain on days 2 and 3 (day 2, −32%, p = 0.014; **Fig. 2a**), consistent with its greater responsiveness to conventional therapies^18,19^. Stratifying by pain duration at the upper tertile of the cohort distribution (24.7 years, displayed at 25 years), shorter-duration pain (<25 yr) responded more strongly to CM stimulation than longer-duration pain, with greater reductions at day 1 (−27%, p = 0.0329) and day 7 (−34%, p = 0.011), and a greater day-averaged reduction (−22%, p = 0.0331) (**Fig. 2b**, Supplemental Fig. 4b). Pain duration was uncorrelated with age (r = 0.13, p = 0.47), and the duration effect was unchanged after adjusting for age (day-averaged −23%, p = 0.031). Together, these exploratory analyses suggest that nociceptive pain and shorter duration may be associated with better LIFU responses, whereas longer-duration and non-nociceptive pain may require additional parameter optimization^20^ or alternative approaches such as deep brain or cortical stimulation to achieve similarly large improvements.

**Figure 2.**
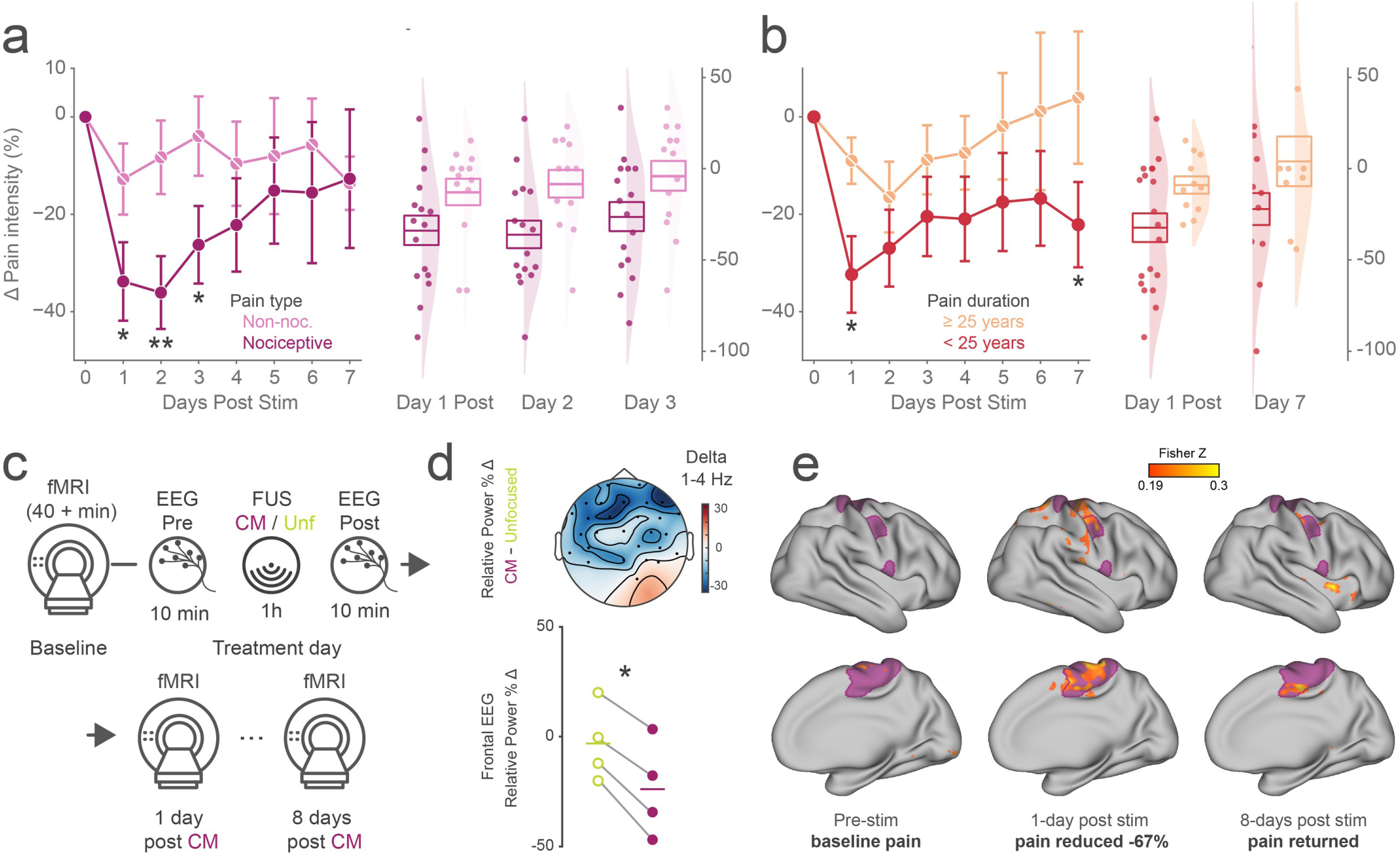
Pain mechanism and pain duration shape the centromedian (CM) response, and a rapid-onset EEG biomarker of CM engagement. **a**) Mean pain intensity (% change from pre-stimulation baseline) across post-stimulation days 1–7 for CM stimulation in nociceptive and non-nociceptive pain (n = 29 participants with centromedian data: 16 nociceptive, 13 non-nociceptive, of 18 and 14 so classified in the cohort); individual-participant distributions are shown for days 2 and 3. Differences were estimated with a linear mixed-effects model with day as a categorical variable (fixed effects: pain subtype, day, pain subtype × day, treatment order; random intercept for subject). Nociceptive versus non-nociceptive: −32% at day 2 (*p = 0.014) and −26% at day 3 (*p = 0.049). **b**) As in a, for CM stimulation in shorter (<25 yr) and longer (≥25 yr) pain duration (22 and 11 in the full cohort; n = 30 with centromedian-arm data, 19 and 11); distributions are shown for days 1 and 7. Differences were estimated with a linear mixed-effects model with day as a categorical variable (fixed effects: duration group, day, duration group × day, treatment order; random intercept for subject). Shorter versus longer duration: −27% at day 1 (*p = 0.0329) and −34% at day 7 (*p = 0.011); day-averaged difference, −22% (*p = 0.0331). Circles and error bars represent the mean ± s.e.m.; distribution insets show individual participants (bars and whiskers, mean ± s.e.m.). **c**) Illustration of EEG, fMRI sub-study design. **d**) Spatially convolved EEG overlay maps show normalized band power change after FUS (post-pre). Bottom row shows mean of frontal electrodes power for CM and Unfocused condition (circles and lines represent individual mean, * p< 0.05, n= 4, Paired t-test with a Benjamini–Hochberg (BH) correction; δ praw=0.0031, pBH=0.0124). **e)** CM seed-based connectivity to cortical areas in participant GPA22, with outlined somato-cognitive action network (magenta). The corresponding maps for GPA38 are shown in Supplemental Fig. 7c.

Next, we examined whether any biomarkers of efficacy might exist in the form of rapid electrocortical signatures. In a substudy we recruited 4 treatment responders (>30% pain intensity reduction) for additional CM and unfocused stimulations. All four participants exhibited responses consistent with their initial stimulations (Supplemental Fig. 5). We measured 10 minutes of eyes closed resting state EEG, during which participants were asked to relax or meditate, immediately before and after CM or unfocused stimulation (**Fig. 2c**). We found significant reductions in frontal delta in all four participants with CM stimulation as compared to unfocused stimulation (paired t-test with a Benjamini–Hochberg (BH) correction; δ p^raw^ = 0.0031, p^BH^ = 0.0124) (**Fig. 2d**). This decrease is consistent with the known involvement of the CM in arousal and sleep-wake regulation^21–23^ and may reflect modulation of these processes, serving as an indirect and rapid acting measure of CM-LIFU engagement.

We also investigated whether LIFU stimulation altered connectivity between the CM and SCAN by leveraging the multi-day suppression effects in nociceptive pain participants. We performed 40–60 minutes of fMRI 1 day prior to and 1 and 8 days after CM stimulation (**Fig. 2c**), of which 2 of the 4 recruited responders (GPA22 and GPA38) had sufficient data quality for analysis (Supplemental Methods). To better understand which portions of CM may have been functionally engaged by ultrasound, we first compared within-SCAN connectivity before and after stimulation to identify which portions of the SCAN are modified most (Supplemental Fig. 6). This revealed spatially heterogeneous changes across SCAN including within the CM node (Supplemental Fig. 6), the site of the sonication. Because correlations don’t determine directionality, we next qualitatively examined whole-brain connectivity from the CM subregion exhibiting the greatest pre-post change. Using this treatment-responsive subregion as a seed, we characterized its connectivity across all three imaging sessions and explored how these patterns corresponded with pain relief (Supplemental Methods, Supplemental Fig. 6). Importantly, the seed was defined independently of behavioral outcomes and without incorporating the day-8 follow-up data. The subsequent analyses were used to qualitatively illustrate the direction and longitudinal evolution of connectivity changes alongside pain relief.

In both individuals we observed increased coupling of the SCAN’s intrathalamic and thalamocortical connectivity during pain suppression (Supplemental Fig. 8). Notably, this was observed both in a participant whose pain relief had reversed by day 8 (GPA22, **Fig. 2e**) and in one whose relief persisted (GPA38, Supplemental Fig. 7c). Concordant with previous findings^24^, a reduction of connectivity to the default mode network was also observed during periods of reduced pain intensity (Supplemental Fig. 7d), potentially suggesting less pain-related rumination^24^. Collectively, these results indicate that noninvasive stimulation targeting the SCAN-linked CM may produce greater suppression of chronic pain than VPL, aligning with evidence that motor cortex stimulation outperforms somatosensory targets. They also suggest a link between action/arousal networks and pain suppression which may explain the link between poor sleep and pain, or suppression of pain during hyperarousal states.

## Data Availability

All data produced in the present study are available upon reasonable request to the authors.

## Acknowledgements

We thank Andrew Thomas, Soffia Cahill, and Tonia Smreczak of Brainbox Ltd for loaning the wireless EEG technology used in the study.

## Author contributions

Methodology: G.A., J.S.B.R., E.D.K., T.H., K.W., K.C., M.U.A., L.M., A.B., A.S., W.L., K.M., R.M., K.P., R.N., E.G., A.H., D.D., O.M.-D., E.T., A.K., J.F., L.S., S.M.N., P.S., N.U.F.D., D.A.F., K.R.M. Writing and conceptualization: G.A., J.S.B.R., E.D.K., T.H., K.W., K.C., L.M., A.B., A.S., W.L., K.M., R.M., K.P., A.H., D.D., A.K., J.F., L.S., S.M.N., P.S., N.U.F.D., D.A.F., K.R.M. Investigation: G.A., J.S.B.R., E.D.K., K.C., A.B., P.S., D.A.F., K.R.M. Visualization: G.A., J.S.B.R., D.A.F., K.R.M. Funding acquisition: K.C., L.M., R.M., K.R.M. Writing – review & editing: All authors

## SUPPLEMENTAL METHODS

### Study participants

We recruited 33 participants with chronic pain persisting for at least 3 months and between the ages of 22 and 80 (mean ± SD, 57.5 ± 15.8 years; 7 male, 26 female) (Supplemental Table 2). Average NRS pain intensity scores had to be at least 3 and a stable medication regimen had to be followed at least 4 weeks prior to enrollment. Exclusion criteria included any participant with a significant psychiatric disease or medical condition, inability to perform a cranial MRI due to behavioral or medical contraindications, and BMI greater than 34 kg/m^2^. All participants gave written informed consent for participation and 29 participants completed the study. 29/33 participants received 1 Hz CM, VPL, and unfocused stimulation in a counterbalanced order; usable post-stimulation NRS diaries for all three conditions were available for 28 participants. Up to 2 additional exploratory target sites were tested in 9/33 participants, for publication at a later date.

## Study Design

Single-blind, prospective, crossover study.

## Study and ethics oversight

The study was approved by the Advarra Institutional Review Board (Pro00081547) and registered at ClinicalTrials.gov (NCT07765108).

## Ultrasound treatments

Prior to participation and each visit, participants were informed that all treatments contained active ultrasound delivery but with different stimulated brain areas. The Attune Neurosciences ATTN201 wearable ultrasound system with two 64 element bilateral arrays was used for delivering ultrasound. The ultrasound parameters consisted of a 500 kHz fundamental frequency, a pulse repetition frequency of 1 Hz, pulse duration of 0.06 seconds, and pulse train duration of 40 seconds, delivered at a pulse train repetition interval of 60 seconds for 60 pulse train repeats with a total active+inactive sonication period of 60 minutes. Targeting was switched from the left to right hemisphere (VPL/CM) at 30 minutes (30 minutes of stimulus per hemisphere). Unfocused ultrasound used random shuffling of element delays from the CM L/R hemisphere targeting protocol.

## Focused ultrasound simulations and safety procedure

Individualized MRI-based neuronavigation was performed using Attune software which integrated each patient’s T1-weighted (MPRAGE) and pseudo-CT (PETRA) images to estimate skull-specific acoustic properties for precise LIFU targeting. Skull density and speed of sound values were assigned using an established mapping from Siemens PETRA ultra-short echo time MRI scans to Hounsfield units based on Miscouridou et al.^25^. Simulation output was calibrated to the device in 3D steerable space as described previously^8^. Simulations were performed at the resolution of the PETRA scans (0.7 mm), with a homogenous bone attenuation assignment of 15.3 dB/cm/MHz based on our previous study with 8 separate temporal window skull fragments^8^. Thermal modeling was performed with k-wave using Pennes bioheat equation, assuming absorption represented 16% of attenuative losses^26^. Thermal simulations assumed a static focus despite lateral shifts. Probabilistic CM and VPL coordinates were: left CM (−10, −22, 4), right CM (14, −22, 4), left VPL (x = −18, y = −21, z = 6), right VPL (x = 18, y = −21, z = 6) in MNI space which were transformed into native anatomy. FUS was delivered using the Attune ATTN201 system, operating at 500 kHz with bilateral 64-element transducer arrays. Session sonications were composed of 1 Hz pulse repetition frequency, 6% duty cycle, applied in 40 s on / 20 s off cycles for 30 minutes per hemisphere (60 minutes total). Element driving voltage and resulting source pressures were fixed for all stimulations irrespective of target or anatomical differences to best equate dosing and peripheral confounds across treatments. Control sessions used unfocused sonication which randomizes delays for each target to produce negligible focal pressure, while delivering the same total ultrasound energy. Device placement accuracy was ensured by use of an augmented reality projection of the device position in addition to mechanical registration tools including a nose bridge fit tool and custom headband used across sessions.

All expected acoustic outputs were within the International Transcranial Ultrasonic Stimulation Safety and Standards Consortium (ITRUSST) guidelines^13^. The maximum simulated brain mechanical index (MI) was 1.39, and the maximum 95th percentile error-tolerance estimate was 1.85, below the ITRUSST threshold of 1.9. No serious adverse events of any kind were associated with the stimulation session. A summary of all adverse effects in the study appears below. Simulated maximum temperature rise in all tissue types was ≤ 0.9 °C, well below the ITRUSST recommended limit of 2 °C (Supplemental Table 1). All sessions were completed and no serious adverse events occurred. The most common sensation was a brief, expected auditory click during sonication. Six of 33 participants reported a mild, transient adverse event: single instances of low mood, sharp temple pain, a burning scalp sensation, a brief periorbital spasm, and two headache events. All resolved without medical intervention and none met criteria for seriousness; two participants declined further visits following a non-serious event. Individual events are detailed in the Adverse event summary below.

## FUS device registration

Participants wore a mock version of the device with 4 fiducial landmarks for each transducer coordinate system. The mechanical nose bridge fit tool and LiDAR and augmented reality guidance system were used to place the device reliably across sessions.

## Clinical measures

To assess changes in pain intensity, we used a pain intensity numerical rating scale assessing "Current Pain," "Best Pain," and "Worst Pain" over the last 24 hours, where participants were instructed that 0 represented "no pain" and 10 represented "the worst pain imaginable"^27^. An average of these three scores was calculated and reported. All NRS and VAS clinical measures were collected on paper scales prior to each stimulation session and device fitting, as well as through daily at-home assessments for at least 7 days following stimulation.

## Stimulus sensory effect ratings

After the stimulation session and device removal, participants were asked to rate the overall “loudness” of the stimulation across the session, where 0 is “inaudible”, and 10 is “extremely loud”. Participants were asked to rate the skin sensation over their temples where 0 is “no feeling at all”, and 10 is “extremely painful”.

## Pain mechanism classification

Participants were classified using a pre-specified rule based on primary ICD-10 code at enrollment, applied blind to outcome and following the IASP mechanistic taxonomy^17,18^. M-chapter codes were classified as nociceptive, with two exceptions: M79.7 (fibromyalgia) was assigned to nociplastic, the prototypical nociplastic syndrome^19^, and M54.1 (radiculopathy) to neuropathic. G-chapter codes and E13.40 were classified as neuropathic. I-chapter (vascular) codes were classified as non-nociceptive. Nociplastic, neuropathic and vascular participants were combined as non-nociceptive for the primary analysis, reflecting their shared absence of an ongoing peripheral nociceptive driver (nociceptive n = 18, non-nociceptive n = 14). The single R-chapter participant (R51.9, primary headache) could not be assigned a peripheral mechanism and was excluded from mechanism-based analyses. The full ICD-10 categorization is shown in Supplemental Figure 9; per-participant assignments are in Supplemental Table 2.

## MRI data acquisition

MRI data were acquired on a 3T Siemens MAGNETOM Cima.X MRI scanner using 64-channel head–neck coils. High-resolution anatomical images were collected using a T1-weighted MPRAGE sequence (TR = 2300 ms, TE = 3.03 ms, 208 slices, 0.94 mm slice thickness). Resting-state fMRI (rs-fMRI) data were collected using a multi-echo EPI sequence (4 echoes, TR=607ms, TE=32ms, 65 slices, 2.5mm slice thickness) in four 10-minute runs, with brief communication between runs to confirm participants remained awake. During rs-fMRI, participants were instructed to relax and remain still, staying awake throughout scanning. Instructions indicated participants kept their eyes closed during the rs-fMRI session.

## MRI preprocessing

Preprocessing followed standard preprocessing procedures. First, DICOM data were converted to BIDS format using dcm2bids. Prior to conventional preprocessing, thermal noise reduction was performed using NORDIC PCA denoising applied separately to each echo (using both phase and magnitude information), with noise estimation supported by additional noise volumes acquired at the end of each functional run^9,28,29^.

Following denoising, fMRI data were preprocessed using fMRIPrep, including susceptibility distortion correction using a reversed phase-encoding approach (topup/PEPolar when applicable) and generation of outputs in CIFTI grayordinate space (e.g., 91k). Echo combination was performed using a T2*-weighted approach to produce an optimally combined BOLD time series.

Post-processing was performed with XCP-D (CIFTI workflow), including despiking (AFNI 3dDespike), and motion parameter filtering using a notch (band-stop) filter targeting respiratory frequencies (e.g., 0.20–0.30 Hz; 12–18 breaths/min). Nuisance regression included 36 parameters comprising rigid-body motion terms (and derivatives/quadratics) and mean tissue signals from gray matter, white matter, and CSF (and derivatives/quadratics). Frames with FD > 0.3 mm were interpolated using neighboring lower-motion frames prior to denoising, and a stricter censoring threshold (FD > 0.2 mm) was applied for downstream functional connectivity computations. Quality assurance outputs from fMRIPrep and XCP-D were reviewed to ensure acceptable data quality before analysis.

## Individualized functional network mapping for neuronavigation

Individualized MRI-based neuronavigation utilized CM coordinates derived from each participant’s resting-state fMRI data. Individual-level functional network maps for the somato-cognitive action network (SCAN) were generated using Precision Confidence Mapping^30^. Briefly, preprocessed BOLD time series in CIFTI grayordinate space (∼91k grayordinates) were motion-scrubbed by excluding frames exceeding framewise displacement (FD) > 0.2 mm^31^. The dense time series was segmented into single-TR units and bootstrapped (with replacement) to create 100 pseudo-datasets by randomly sampling and shuffling temporal segments. For each bootstrapped dataset, functional network labels were assigned at the grayordinate level using a template-matching community detection procedure^9^. From these bootstrap-derived assignments, network confidence maps were generated for SCAN, and the CM node within that network was identified and used as an individualized target for neuronavigation.

In cases where CM nodes were not clearly identified from an individual’s PCM-derived maps (e.g., low confidence or ambiguous assignments), CM targets were instead localized using the MIDB probabilistic atlas SCAN parcellation^9^, and the corresponding atlas-defined CM node coordinates were used for neuronavigation.

## Pre-post SCAN connectivity stability analysis for stimulation-responsive CM seed definition

Within-network grayordinate-wise functional connectivity stability was assessed by computing pairwise Pearson correlations between each grayordinate’s within-network connectivity profile across two independent fMRI sessions (pre and post stimulation). Specifically, for each functional network (defined with the Precision Confidence Mapping approach), the within-network connectivity submatrix was extracted from the dense connectivity (dconn) matrices of sessions 1 and 2. Each dconn represents the full pairwise Pearson correlation matrix across all 91,282 grayordinates, computed from resting-state BOLD timeseries at FD < 0.2 mm after spatial smoothing (σ = 2.25 mm) (Supplemental Fig. 6a).

For each network, a k × k submatrix was extracted from each session’s dconn (where k is the number of grayordinates assigned to that network). Diagonal elements (self-connections) were set to NaN to exclude artifactual unit correlations. The session-to-session stability of each grayordinate’s connectivity profile was then quantified by computing the Pearson correlation between its row vector in session 1 and its corresponding row vector in session 2. This was computed efficiently via row-wise z-score normalization: each row was mean-centered and divided by its standard deviation, and the elementwise product of the two z-scored matrices was averaged across columns. Rows with zero variance in either session were excluded (set to NaN) (Supplemental Fig. 6a).

The resulting scalar r value per grayordinate (ranging from −1 to 1) reflects the degree to which that location’s connectivity fingerprint within its network is reproducible across sessions. Lower r values indicate less stable within-network connectivity profiles across sessions, and thus greater pre-post change. Results were saved as dscalar CIFTI files for visualization on the cortical surface and subcortical structures using Connectome Workbench wb_view v1.5.0 (Human Connectome Project, Washington University School of Medicine)^32^ (Supplemental Fig. 6b).

This pre-post stability analysis revealed SCAN clusters within CM and cortex whose connectivity profiles changed most strongly from pre-stimulation to 1 day post-stimulation. To focus subsequent analyses on the portion of CM showing the strongest stimulation-related effects, we defined a stimulation-responsive CM seed from the CM grayordinates with the greatest pre-to-post change. Specifically, we selected the bottom 20% of CM grayordinates ranked by within-SCAN connectivity profile similarity, where lower similarity indicated greater pre-to-post change. This binarized CM subregion was then used as the seed for whole-brain connectivity analyses across all available longitudinal sessions in the same participants, including the 8-day follow-up session shown in Figure 2. This seed-definition step was used to localize the CM subregion most responsive to stimulation, rather than as an independent confirmatory test that CM connectivity changed after stimulation.

## EEG acquisition and preprocessing

The Smarting PRO 32-channel gel headset (mBrainTrain, Serbia) was used to acquire all recordings with a sampling rate of 250 Hz and electrodes placed according to the International 10–20 system. 10 minutes of eyes open awake EEG was recorded followed immediately by 10 minutes of eyes closed awake recordings. EEG was performed immediately before and after stimulation. Participants were asked to relax or meditate for the duration of the recording. During eyes closed recordings, 2 brief reminders were verbally given to stay awake. Time-synched system event markers were used to indicate when eyes open and eyes closed recording had begun.

## EEG Signal Processing

Channels with impedances greater than 20 kΩ were excluded from analysis across all recordings for a given participant. Channels with a mean PSD z-score above 3.5 or below -3.5 were removed as well as remaining channels which were only present for a single participant. 10s were removed at the start and end of each eyes open and eyes closed recording. Only eyes closed recordings were used for further analysis. Motion artifact was manually removed for all recordings, in addition to time-stamps recorded during the session when the participant was observed to make movement (e.g., cough, shift in their seat). Standard EEG preprocessing techniques were conducted in Python using MNE library tools and involved a 1-40 Hz bandpass filter, notch filter at line noise frequency, and common average referencing across all channels.

Power spectral density was calculated for each recording in epochs of 5s using Welch’s method^33^. Relative band power was then calculated for each recording where each band power was divided by the total band power and multiplied by 100. Finally, the percentage change of the relative power between pre stimulation and post stimulation recording was calculated.

Topographical maps reported the difference between CM and unfocused average relative power percent change for each channel averaged across participants. A paired two-tailed t-test comparing CM with unfocused stimulation (equivalently, a one-sample t-test on the CM-minus-unfocused difference) was performed for average frontal electrodes (Fp1, Fp2, F7, F3, Fz, F4, F8, FT9, FT10, FC5, FC1, FC2 and FC6) across 4 frequency bands (delta = 1-4 Hz, theta = 4-8 Hz, alpha = 8-13 Hz and beta = 13-30 Hz). Benjamini–Hochberg correction was applied to account for multiple comparisons.

## QUANTIFICATION AND STATISTICAL ANALYSIS

### Linear mixed-effects model for time series data

Statistical analyses were performed using linear mixed-effects models implemented in Python (statsmodels v0.14), with models estimated using restricted maximum likelihood and Powell optimization. The study employed a within-participant crossover design in which each participant received three stimulation conditions (CM, VPL, and unfocused control) in counterbalanced order across separate sessions, introducing within-participant correlation that must be accounted for in the analysis alongside potential treatment order effects such as learning, carryover, or time-related changes.

Analyses are reported in two tiers. Tier 1 comprises the within-condition tests of change from pre-stimulation baseline (Supplemental Fig. 2d, Supplemental Fig. 4a); because the protocol did not designate a single post-stimulation day as a primary endpoint, the seven day-specific tests within each condition were corrected by the Benjamini–Hochberg false-discovery rate (FDR). Tier 2 comprises the between-target (Fig. 1f), pain-mechanism (Fig. 2a) and pain-duration (Fig. 2b, Supplemental Fig. 4b) comparisons, which are exploratory and are reported with nominal, uncorrected p-values, as is appropriate for hypothesis-generating analyses. Day was modelled as a categorical factor where the question was when an effect occurred, or where the between-group difference was non-monotonic across the week; and as a continuous term where that difference changed approximately monotonically, so that its magnitude at onset and its rate of change could be estimated jointly in a single test. This choice was fixed for each analysis on the shape of the effect being estimated, not on the resulting p-value. All tests were two-tailed at α = 0.05.

Change from pre-stimulation baseline (Supplemental Fig. 2d). For each condition separately, the order-adjusted mean change from baseline at each day was estimated from NRS % Change ∼ 0 + C(Day) + Order + (1|Subject). Suppressing the intercept makes each day coefficient the estimated mean percent change at that day, which is tested directly against the null of no change. The seven within-condition day tests were then FDR-corrected within that condition. Because a single-arm change from baseline is the analysis most sensitive to distributional assumptions and to a small number of large responders, each day was additionally tested at the participant level by a one-sample t-test, a Wilcoxon signed-rank test and an exact sign test; these agreed with the model on every day identified as significant. The same model fit within the nociceptive subgroup provides the inferential test accompanying the day-1 dendrogram in Supplemental Fig. 4a. Because all three conditions delivered active ultrasound, these estimates are within-condition before-and-after changes rather than placebo-controlled effects.

CM versus VPL (Fig. 1f). The CM−VPL difference declines approximately monotonically across the week, so this contrast was fit as a single trajectory model restricted to the two active arms, NRS % Change ∼ Treatment × Day + Order + (1|Subject), with Day continuous. Two parameters are reported, both from this single fit and both shown in Fig. 1f: the CM−VPL difference at day 1, and the Treatment × Day interaction, that is, the rate at which this difference changes per day. Robustness was assessed with the day-1 contrast from the corresponding categorical-day model, a paired t-test, and a Wilcoxon signed-rank test on day-1 within-participant differences. Because participants varied widely in the magnitude of their response (between-participant s.d. of the mean centromedian response, 29%), the model was also refit with a random slope for treatment in addition to the random intercept. The day-1 difference was larger but less precisely estimated (−15.6%, s.e. 7.7, p = 0.044) and the Treatment × Day interaction was stronger (+4.3% per day, p < 0.0001), so neither conclusion depends on the random-intercept-only specification. Because the two active arms differed slightly in simulated target peak pressure (−7.2%; Supplemental Table 1), three post hoc sensitivity analyses tested whether that difference could account for the CM−VPL effect, using the per-participant, per-hemisphere simulated estimates behind Supplemental Table 1. First, simulated target peak pressure was added to the trajectory model as a fixed effect; the CM advantage was essentially unchanged (day 1, −13.1% to −12.4%, p = 0.009 to 0.015; Treatment × Day, +4.05 to +4.04% per day, p = 0.0038 to 0.0039), as it was when target ISPPA was substituted. Second, each participant’s VPL-minus-CM pressure deficit was regressed on that participant’s own CM−VPL pain difference, the dose-response the confound predicts; the association was null (Pearson r = 0.18, p = 0.34; Spearman ρ = −0.01, p = 0.94), accounting for 3% of the between-participant variance. Third, within each active arm separately, simulated peak pressure varied across participants by 184% (CM) and 161% (VPL) — more than twenty times the 7.2% between-target difference — without grading the response (CM r = 0.08, p = 0.69; VPL r = −0.18, p = 0.33), and with opposite signs in the two arms. These analyses provide no evidence that the pressure difference accounts for the target effect; with n = 30 they cannot exclude a small contribution, and the covariate model is necessarily near-collinear because VPL pressure is lower in 29 of 30 participants.

Pain mechanism and pain duration (Fig. 2a, Fig. 2b). Both of these between-group differences are non-monotonic across the week, so each was fit within the CM arm with a categorical day-by-day model, NRS % Change ∼ Group × C(Day) + Order + (1|Subject), where Group is the nociceptive-versus-non-nociceptive indicator (Fig. 2a) or the shorter-versus-longer duration indicator (Fig. 2b). Day-specific group contrasts were formed by the delta method. These two models did not converge when a random slope for day was added, so they are reported with a random intercept only. The day-averaged group effect is additionally reported from the corresponding additive model, NRS % Change ∼ Group + C(Day) + Order + (1|Subject).

Active conditions versus the unfocused control (Supplemental Fig. 2d). A difference in within-condition significance is not a test of a difference between conditions, so each active target was additionally contrasted directly against the unfocused control. Rather than fitting the two comparisons separately, a single model was fit to all three arms with the unfocused condition as the reference level, NRS % Change ∼ Arm × C(Day) + Order + (1|Subject), so that both active-versus-control effects are estimated against a common control and a common residual. Day-specific contrasts were formed by the delta method, and the day-averaged effect of each arm is reported from the corresponding additive model, NRS % Change ∼ Arm + C(Day) + Order + (1|Subject). Day is categorical here because the two active arms differ from control at opposite ends of the week, so a single day-averaged number understates both. These are Tier 2 comparisons and are reported with nominal, uncorrected p-values.

A pre-specified phenotype model tested whether each active target’s effect relative to the unfocused condition depended on pain mechanism: NRS % Change ∼ Treatment × PainSubtype + Day + Order + (1|Subject), where PainSubtype is a binary indicator for dominant pain type (nociceptive vs. non-nociceptive) and Day is included as a covariate to control for time-related variation.

Participants were assigned to dominant pain subtypes by the pre-specified ICD-10 rule described in Supplemental Methods (“Pain mechanism classification”), applied blind to outcome; nociceptive pain denotes pain arising primarily from tissue damage or inflammation with intact somatosensory function, and non-nociceptive pain comprises neuropathic, nociplastic and vascular mechanisms. Treatment effects were tested using t-statistics with residual degrees of freedom, with all tests two-tailed at α = 0.05, and simple effects for interaction models computed by summing relevant coefficients with standard errors derived from the covariance matrix using the delta method.

Mixed-effects models were chosen over repeated-measures ANOVA because they accommodate missing data, do not require sphericity assumptions, and provide greater flexibility in modeling complex fixed-effect structures. Order adjustment controls for period effects inherent in crossover designs, random intercepts allow participants to have different baseline pain levels while assuming similar relative treatment responses, and separate within-condition models for the change-from-baseline analyses reflect the distinct neuroanatomical targets and independent mechanistic hypotheses consistent with regulatory guidance for trials with multiple treatment arms (ICH E9)^34^.

Statistics and reproducibility. In all longitudinal panels, circles and error bars denote the mean ± s.e.m. across participants, and distribution insets show one point per participant. Sample sizes are numbers of participants unless stated otherwise; because the crossover is incomplete for some participants, the number contributing to a given condition or day varies and is given exactly, per panel, in Supplemental Table 3. No participants or observations were excluded from any analysis other than the single participant who could not be assigned a pain mechanism (excluded from mechanism-based analyses only), and missing sessions and missing diary days were handled by the model likelihood rather than by imputation or listwise deletion. Two withdrawals are outcome-related and so are not missing at random. One participant, the largest centromedian responder in the cohort (mean −93% across days 1–7), completed the centromedian and ventroposterolateral arms but withdrew before the unfocused session following complete resolution of pain; a second withdrew after a non-serious adverse event having completed four post-stimulation days of the centromedian arm only. Both therefore contribute no unfocused data, so the strongest responders are missing from the control arm, which could inflate or attenuate the active-versus-unfocused contrasts. In a tipping-point analysis, both participants were assigned a hypothetical unfocused session with the same percent change on each of days 1–7 and the active-versus-unfocused models were refit. The day-averaged centromedian effect remained significant (p < 0.05) unless both would have shown at least a 70% reduction in pain after unfocused stimulation, and the ventroposterolateral effect unless both would have shown at least 52%; among the 30 participants who received unfocused stimulation, the mean week-long change was −6% and the largest −60%. The day-1 centromedian effect remained significant at every assigned value, including complete relief (−15.8%, p = 0.036). No statistical method was used to predetermine sample size. Allocation to condition order was counterbalanced and participants were blind to condition; investigators were not blind during data collection, but pain-mechanism classification, the only outcome-relevant subgrouping, was performed blind to outcome from the enrollment ICD-10 code. All tests were two-tailed. Supplemental Table 3 gives, for every figure panel, the quantity plotted, the exact n and what n represents, the statistical model or test, how multiplicity was handled, and the exact test statistics and p-values; panels that are descriptive and carry no inferential test are identified as such.

## Pain Duration Stratification

Chronic-pain duration was dichotomized at the upper tertile of the cohort distribution (66.7th percentile = 24.7 years). As a supporting descriptive analysis, an optimal cutpoint was estimated using maximally selected rank statistics (rank-sum statistic evaluated across all candidate thresholds retaining at least five participants per group)^35^, with a permutation null used to correct for multiple-threshold testing. The data-derived optimum (26 years) coincided with the tertile boundary and with a gap in the observed duration distribution (no participant between 24 and 26 years), but did not reach significance against its permutation null (max |Z| = 1.70, permutation p = 0.36); the split is therefore reported as a pre-specified stratification rather than a data-optimized threshold. For display, the cutpoint is shown at 25 years, which produces an identical partition (22 shorter- vs 11 longer-duration participants; 19 vs 11 with usable CM-arm data).

## Linear mixed-effects model for VAS session data

Within each session, change in pain was rated on a 0–100 visual analog scale (VAS), and stimulus loudness and stimulus sensation on 0–10 scales (Supplemental Fig. 2b). To accommodate the repeated-measures crossover structure and retain participants with incomplete crossovers, each outcome was analyzed with a linear mixed-effects model containing a fixed effect of stimulation condition and a random intercept for participant, with the unfocused control as the reference level; the two fixed-effect contrasts (CM vs unfocused, VPL vs unfocused) thus tested whether each active target altered the outcome relative to control. Models were fit by restricted maximum likelihood with Powell optimization, and contrasts are reported as estimates with 95% confidence intervals and Wald p-values. As a sensitivity analysis, the absolute VAS change (VAS₆₀ − VAS₀) was modeled using all sessions. Analyses were performed in Python using statsmodels, with significance set at α = 0.05.

## SUPPLEMENTAL INFORMATION

### Adverse event summary

Six out of 33 participants in the study reported mild, transient adverse events. One participant (GPA06) reported a single-day episode of low mood following CM stimulation and declined further visits; another (GPA09) experienced sharp temple pains several days after VPL stimulation that resolved within 24 hours. A third participant (GPA28) noted a burning sensation behind the ears and on the scalp following VPL stimulation, not proximal to the ultrasound source or target, which largely abated by follow-up (with only occasional recurrences). GPA34 experienced a 3–4 second left-eye spasm after CM stimulation that did not recur. Two participants reported headache-type events: GPA37 attributed post-session headache following unfocused stimulation to headband tightness (which resolved and did not recur), and GPA41 had an anticipated migraine following CM stimulation that cleared by the following morning. No AEs met criteria for seriousness, all resolved without medical intervention, and no participants withdrew due to safety concerns.

Four out of 33 participants dropped out of the study after completing 1-2 stimulation sessions. One participant (GPA18) dropped out 9 days after VPL stimulation due to undisclosed surgical scheduling. Another participant (GPA16) completed both VPL and CM stimulation, and dropped out 14 days after CM stimulation due to complete resolution of pain. The third participant (GPA06) completed only CM stimulation and dropped out 5 days following the visit due to a disinterest in continuing the study after a non-serious adverse event; another (GPA28) completed unfocused and VPL stimulation, then dropped out 7 days following VPL stimulation due to disinterest following a non-serious adverse event.

## Radiological assessment of safety

Although no safety issues should be expected within the ITRUSST guidelines^13^ followed in this study, CM stimulation was performed on three individuals with chronic pain at an independent study site so that a more in-depth safety evaluation could be carried out. This assessment comprised radiological review for inflammation, tissue damage, microbleed, or any other abnormality, performed 1 day prior to and 1 or 3 days post stimulation. No findings of concern were noted and no adverse events were reported by any of the three participants.

---

**Supplemental Figure 1.**
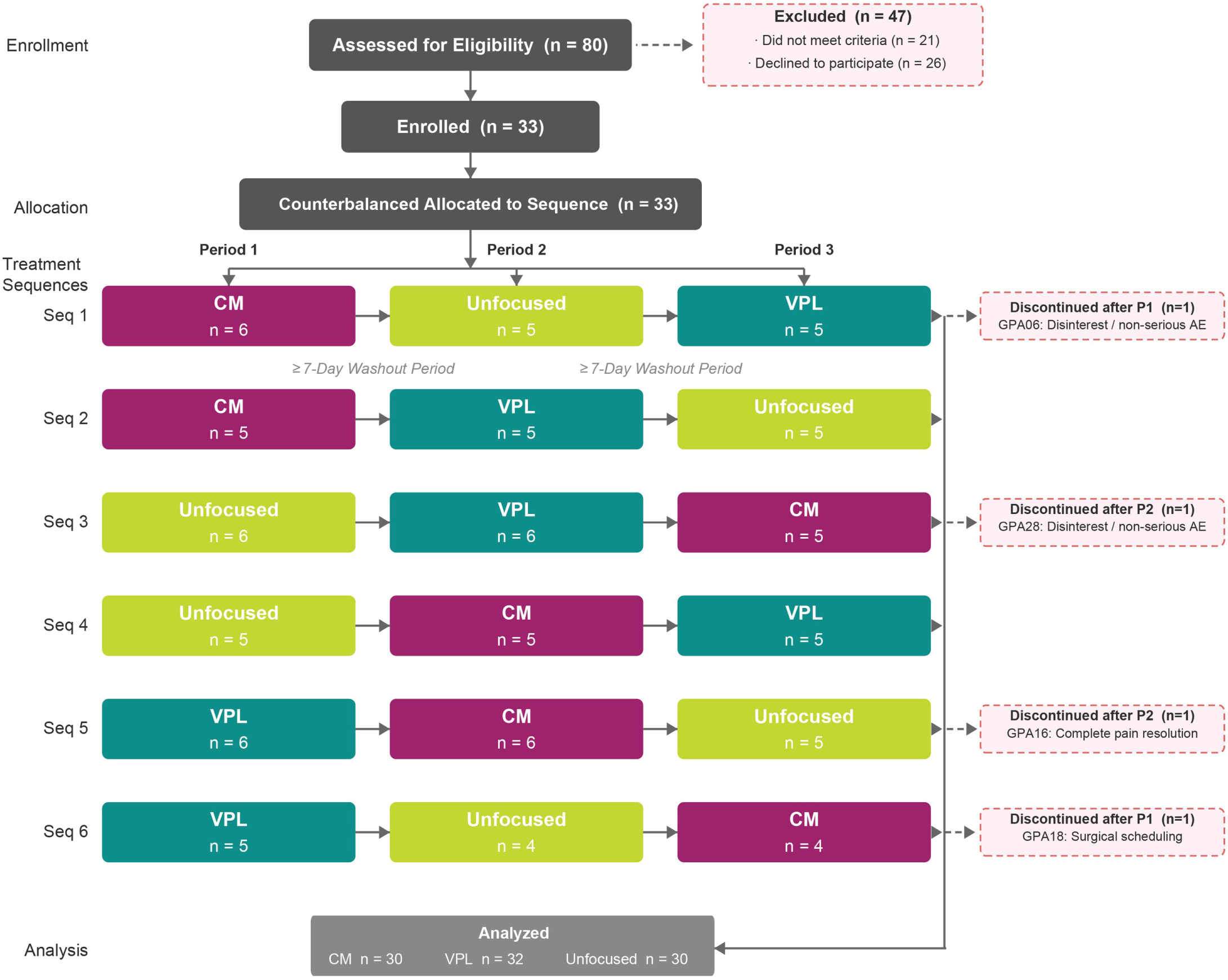
CONSORT diagram of participant flow through phases of within-participant crossover study.

**Supplemental Figure 2.**
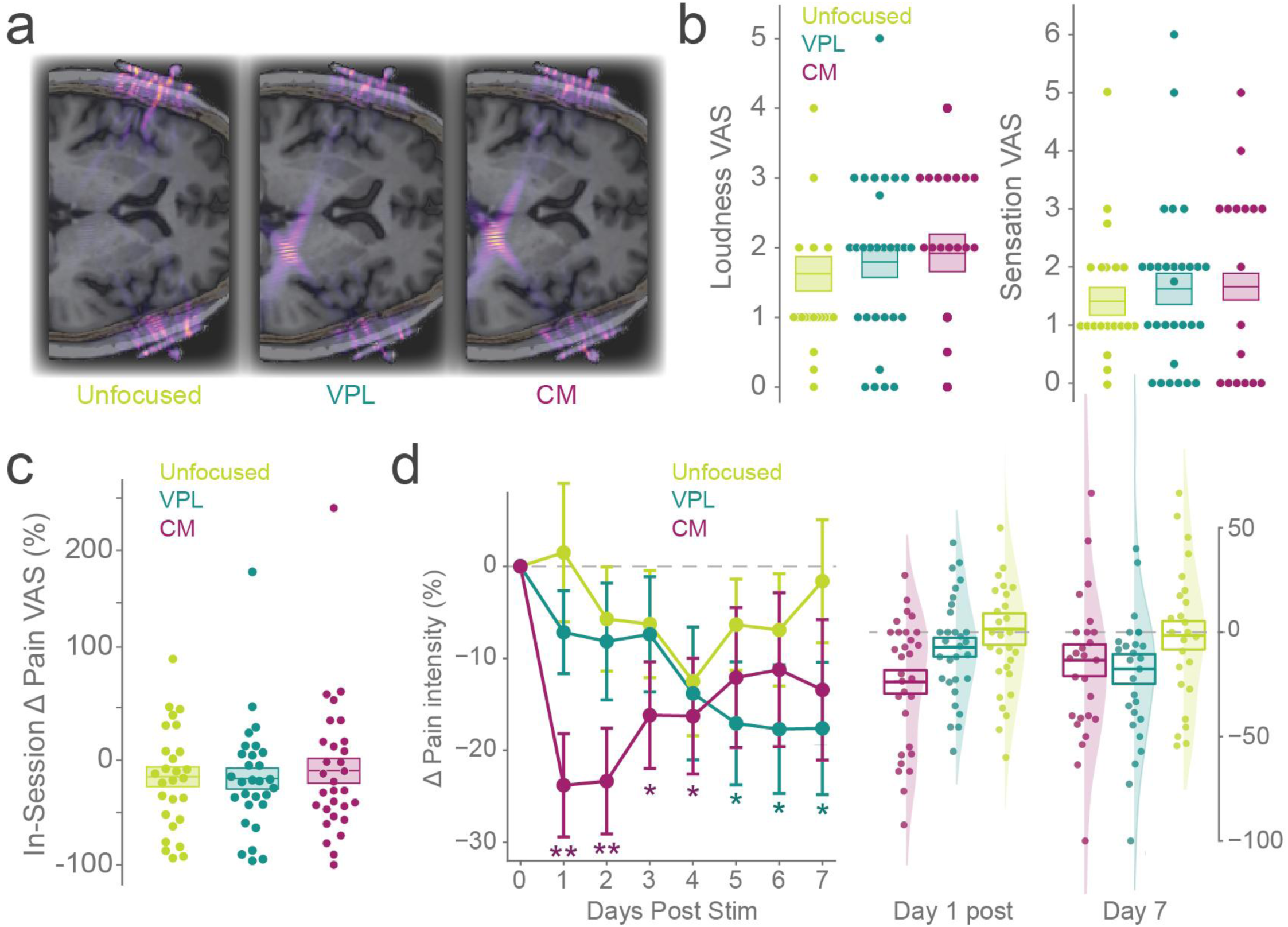
**a**) Simulated intensity FUS crossbeam overlaid on axial cross-section of T1-weighted MRI for CM, VPL and unfocused stimulation. **b**) Participant perception of loudness and sensation after CM, VPL and unfocused stimulation (Bars represent mean ± S.E.M. and circles represent each participant). Neither target significantly differed from unfocused stimulation (Linear mixed effects model, loudness: CM p = 0.55, VPL p = 0.84; sensation: CM p = 0.45, VPL p = 0.47). **c**) Visual analogue scale (VAS) pain intensity % change from baseline immediately after CM, VPL and unfocused stimulation (Bars represent mean ± S.E.M. and circles represent each participant). **d**) Mean pain intensity (% change from pre-stimulation baseline) across post-stimulation days 1-7 for CM, VPL, and unfocused stimulation (n = 33 participants contributing at least one condition: 30 CM, 32 VPL, 30 unfocused; the number contributing to each day varies with missing diary days); individual-participant distributions are shown for days 1 and 7. For each condition, the change from baseline on each day was tested against zero using a linear mixed-effects model with day as a categorical factor (fixed effects: day, treatment order; random intercept for subject), with p-values corrected across days within each condition by the false-discovery rate (FDR). CM significantly reduced pain on days 1–4 (day 1, −24%, FDR p = 0.001) and VPL on days 5–7 (day 7, −18%, FDR p = 0.019); unfocused stimulation showed no significant change. FDR-corrected *p < 0.05, **p < 0.01, ***p < 0.001 vs baseline. Asterisks denote change from baseline within each condition; the direct contrasts of each active target against the unfocused condition are reported in the Results and in Supplemental Table 3.

**Supplemental Figure 3.**
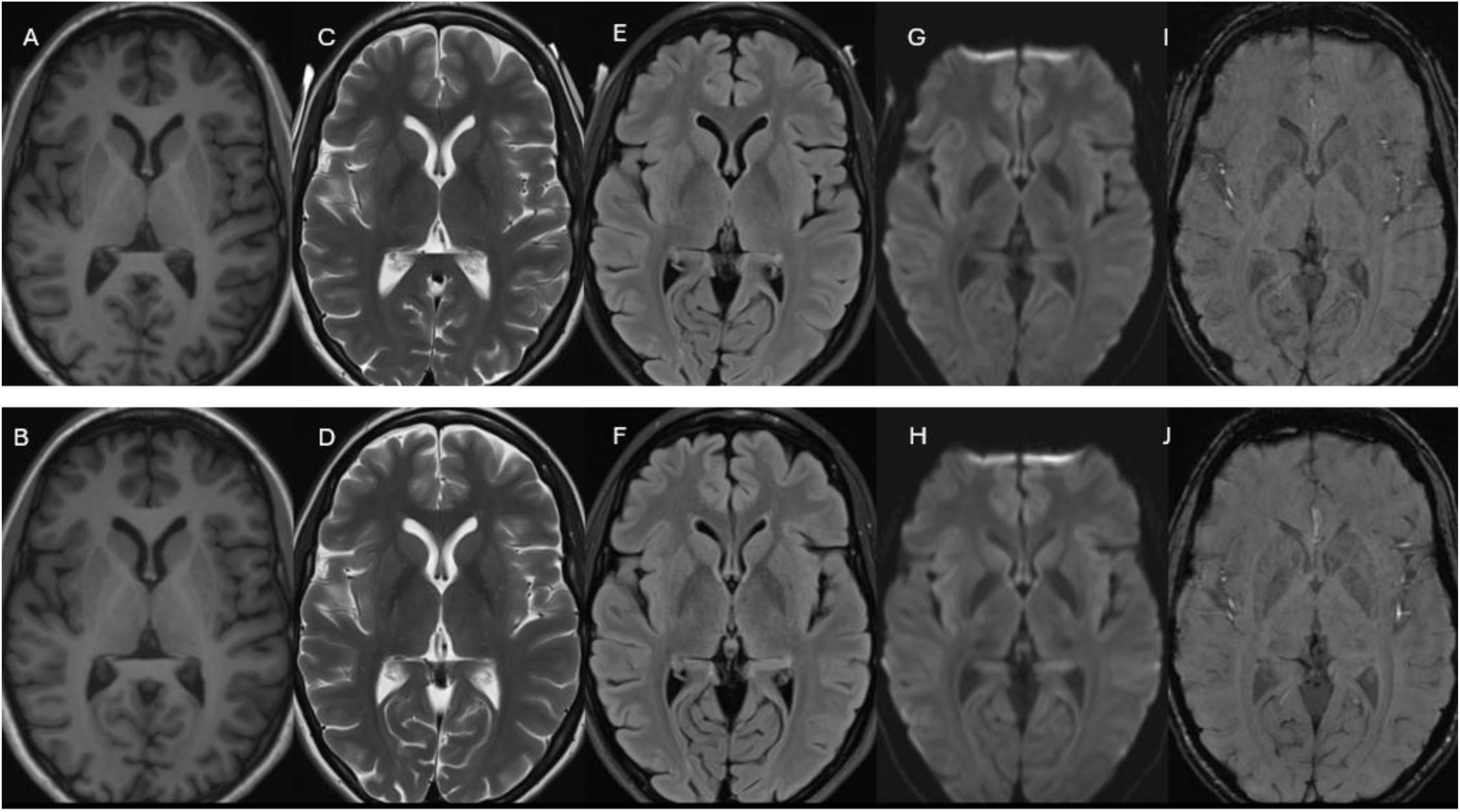
Representative, paired, pre-treatment (top row) and post-treatment (bottom row) diagnostic MR sequences in participant 3. The diagnostic battery includes: volumetric T1 MPRage (a, b); T2 Turbo Spin Echo (c, d); FLAIR/Fluid-Attenuated Inversion Recovery (e, f); 30-Directional B1000 Diffusion-Weighted Imaging (g, h); and SWI/Susceptibility-Weighted Imaging (i, j).

**Supplemental Figure 4.**
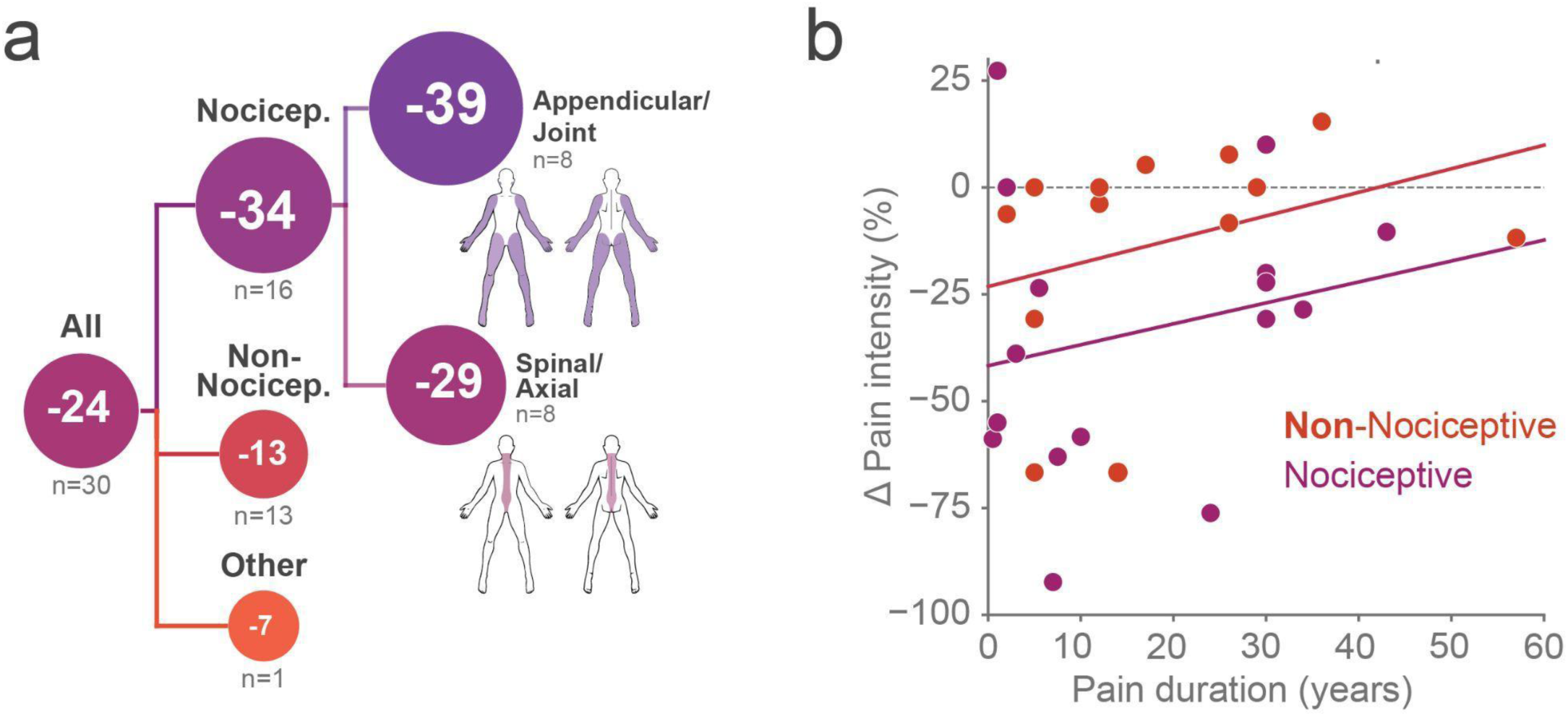
**a**) Dendrogram showing % change in pain intensity 1-day post CM stimulation (3/33 participants missing data point) across subdivisions of chronic pain. **b**) Scatter plot of participant reported pain duration (yrs) versus pain intensity % change 1 day post CM treatment.

**Supplemental Figure 5.**
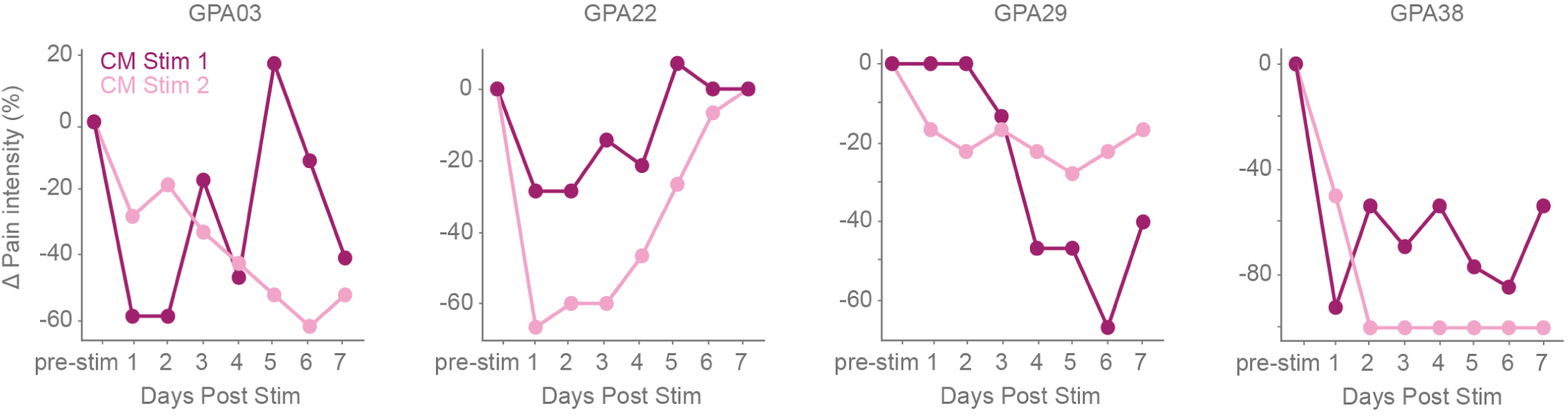
Pain intensity % change from baseline across post-stimulation days 1-7 for participants (n = 4, GPA03, GPA22, GPA29, GPA38) who received a 2^nd^ CM stimulation within the EEG/fMRI sub study.

**Supplemental Figure 6.**
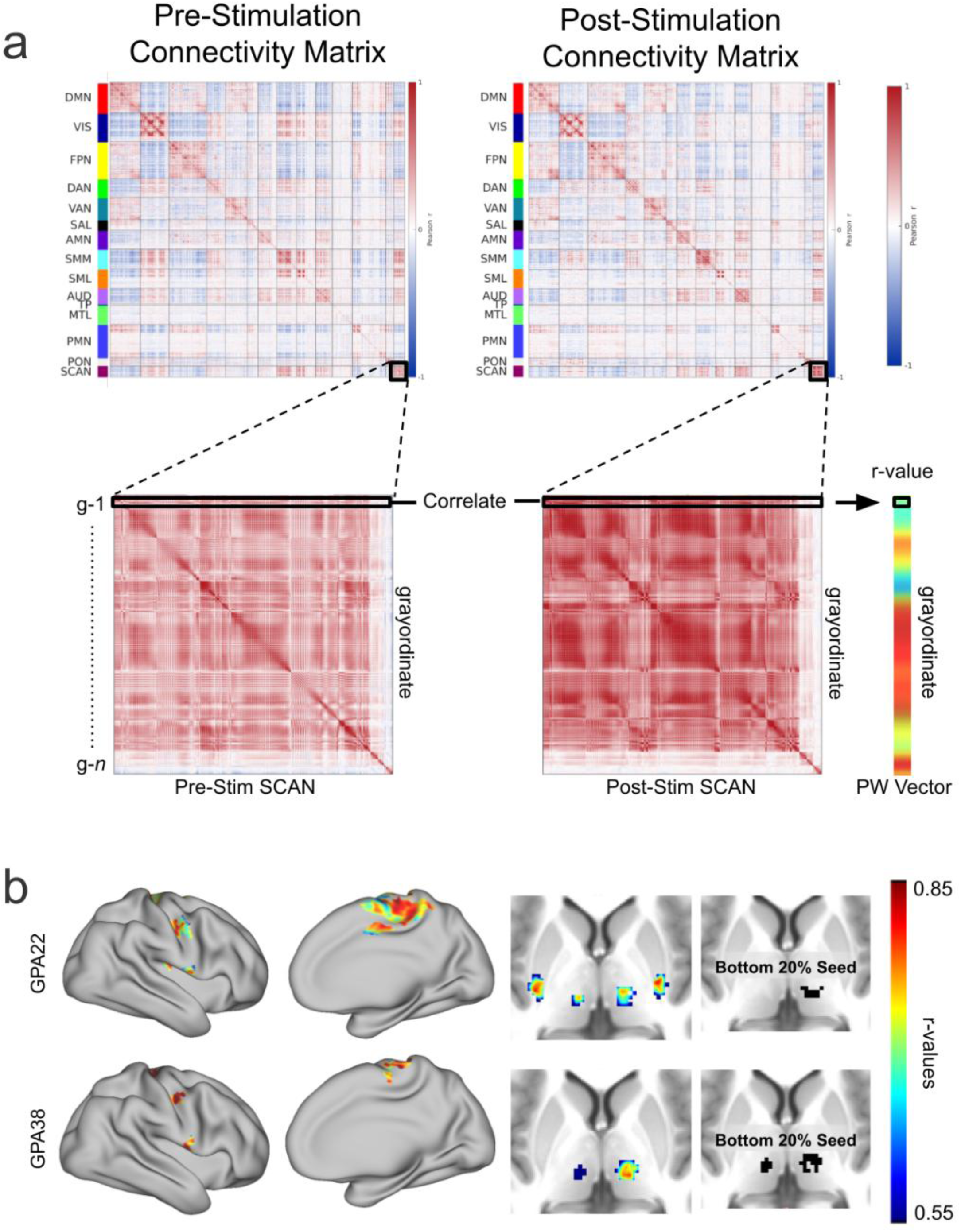
Grayordinate-wise pre-post SCAN connectivity stability analysis for stimulation-responsive CM seed definition. **a**) Dense connectivity matrices were generated from pre- and post-stimulation resting-state fMRI data for each participant. Participant-specific functional networks were defined using the Precision Confidence Mapping approach, and the SCAN within-network submatrix was extracted from each session’s full connectivity matrix. For each SCAN grayordinate, defined as a cortical surface vertex or subcortical voxel in CIFTI space, the corresponding row in the pre-stimulation matrix was correlated with the matching row in the post-stimulation matrix. This yielded one Pearson correlation coefficient per grayordinate and produced a grayordinate-wise vector of r values reflecting the stability of each grayordinate’s within-SCAN connectivity profile across sessions. Lower r values indicate lower pre-post similarity, and therefore greater pre-post change. **b**) r values were projected back onto the brain in GPA22 (top) and GPA38 (bottom). Regions with the lowest stability were observed in both cortex and the centromedian nucleus (CM). Since averaging across the full CM node could dilute localized stimulation-related effects, the bottom 20% of r values within the CM SCAN node were binarized to define a stimulation-responsive CM seed for follow-up whole-brain connectivity analyses in Figure 2. This seed was used to characterize connectivity from the CM subregion showing the largest pre-post change in within-SCAN connectivity profile.

**Supplemental Figure 7.**
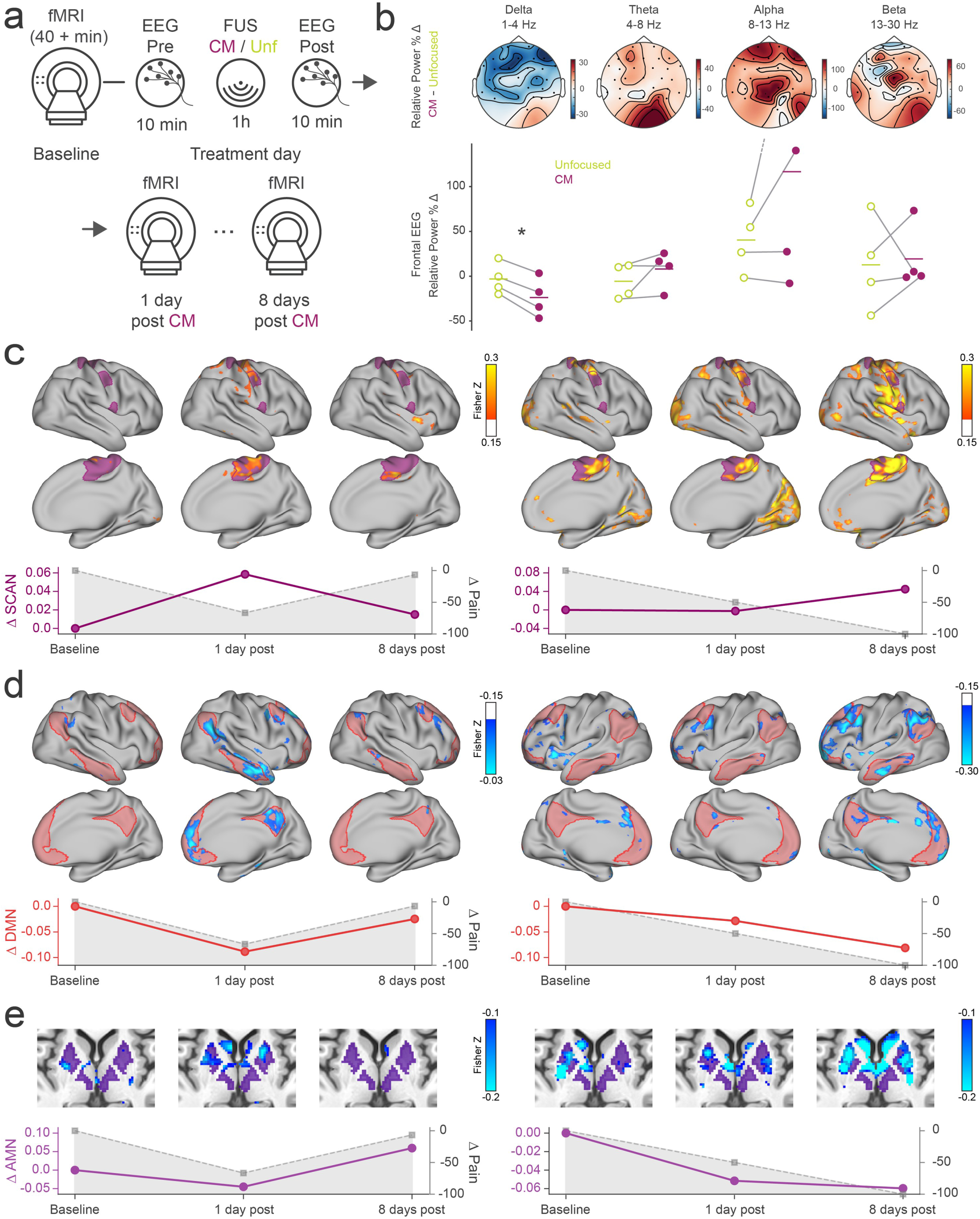
E**x**tended **EEG and seed-based connectivity analyses for the sub-study. a) Illustration** of EEG, fMRI sub-study design (replicate of Fig. 2c). **b**) Spatially convolved EEG overlay maps show normalized band power change after FUS (post-pre). Bottom row shows mean of frontal electrodes power for CM and Unfocused conditions (circles and lines represent individual mean, * p< 0.05, n= 4, Paired t-test with a Benjamini–Hochberg (BH) correction; δ p^raw^=0.0031, p^BH^=0.0124; θ p^raw^=0.1957, α praw=0.2513; β p^raw^=0.8294). **c)** Treatment responsive CM seed-based connectivity (Supplemental Fig. 6) to cortical areas in participants GPA22 (left) and GPA38 (right), with outlined somato-cognitive action network (magenta) and **d**) default mode network (red). Network outlines were derived from the MIDB probabilistic atlas. Line plot shows mean Fisher-z connectivity between the CM seed and the cortical SCAN or DMN networks with % change in pain intensity (grey) at baseline, day 1, and day 8 post stimulation. e) Treatment responsive CM seed-based connectivity to subcortical areas, with outlined action mode network (AMN; purple). Line plot shows mean Fisher-z connectivity between the CM seed and subcortical AMN voxels with % change in pain intensity (grey) at baseline, day 1, and day 8 post stimulation.

**Supplemental Figure 8.**
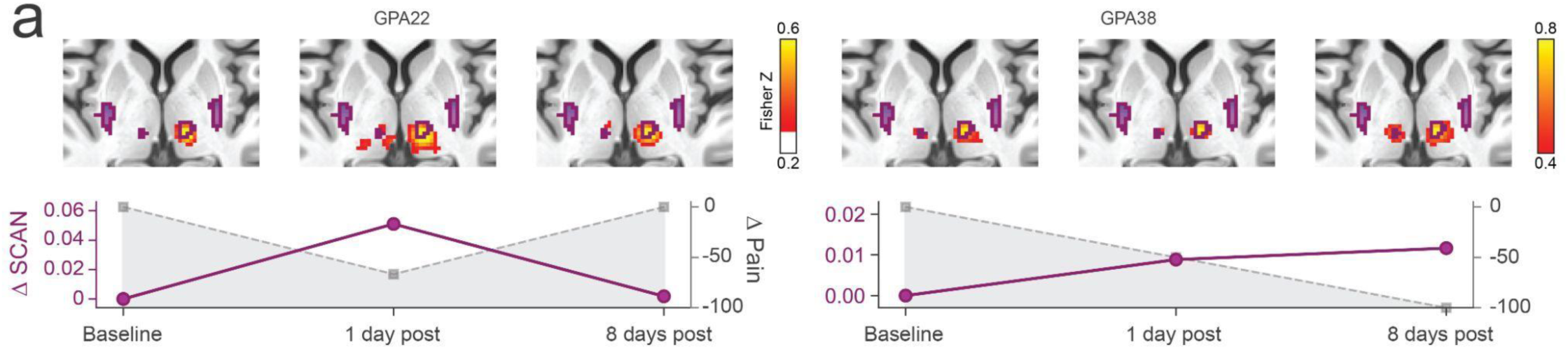
Subcortical SCAN coupling with pain suppression. a) CM seed-based connectivity to subcortical areas is shown for both participants, with outlined SCAN (magenta). Line plot shows mean Fisher-z connectivity between the CM seed and all subcortical SCAN network voxels with % change in pain intensity (grey) at baseline, day 1, and day 8 post stimulation. b) As in a, for the subcortical action mode network (AMN; purple).

**Supplemental Figure 9.**
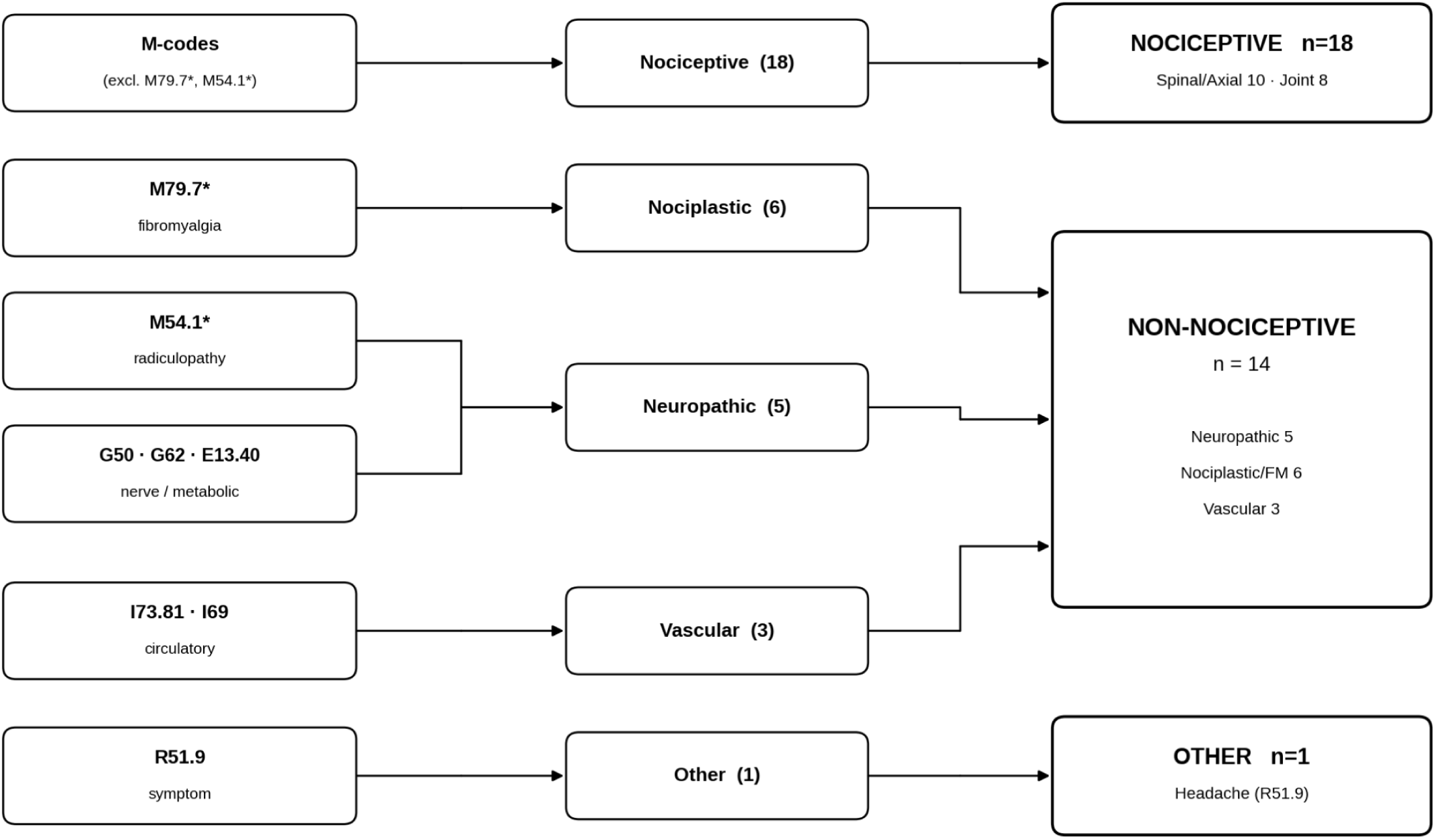
ICD-10 code based categorization of pain types.

**Supplemental Table 1.**
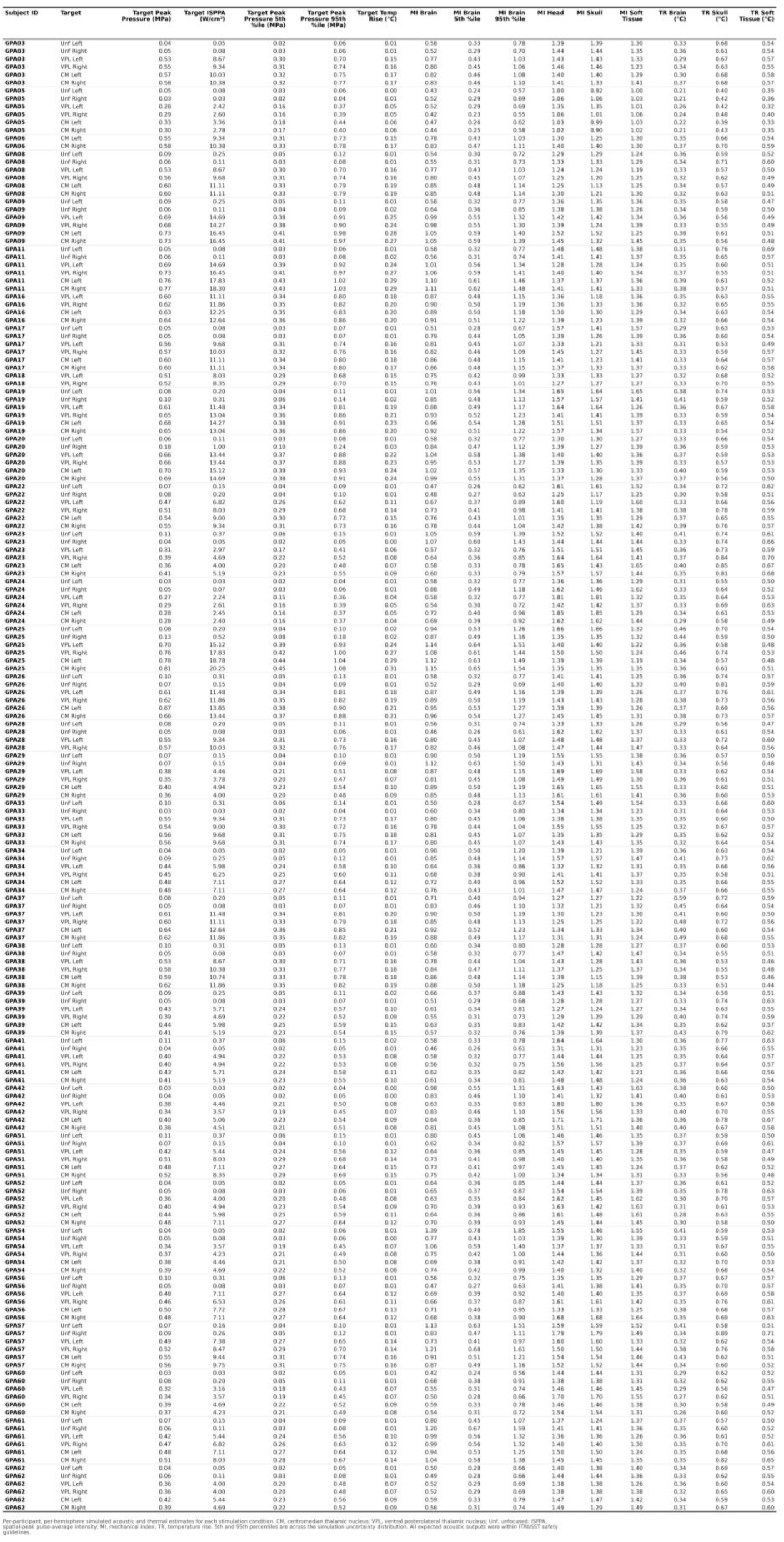
Calibrated simulation safety estimates of stimulations.

| **Subject ID** | **Target** | **Target Peak Pressure (MPa)** | **Target ISPPA (W/cm<sup>2</sup>)** | **Target Peak Pressure 5th %ile (MPa)** | **Target Peak Pressure 95th %ile (MPa)** | **Target Temp Rise (°C)** | **MI Brain** | **MI Brain 5th %ile** | **MI Brain 95th %ile** | **MI Head** | **MI Skull** | **MI Soft Tissue** | **TR Brain (°C)** | **TR Skull (°C)** | **TR Soft Tissue (°C)** |
|---|---|---|---|---|---|---|---|---|---|---|---|---|---|---|---|
| **GPA03** | Unf Left | 0.04 | 0.05 | 0.02 | 0.06 | 0.01 | 0.58 | 0.33 | 0.78 | 1.39 | 1.39 | 1.30 | 0.33 | 0.68 | 0.54 |
| **GPA03** | Unf Right | 0.05 | 0.08 | 0.03 | 0.06 | 0.01 | 0.52 | 0.29 | 0.70 | 1.44 | 1.44 | 1.35 | 0.36 | 0.61 | 0.54 |
| **GPA03** | VPL Left | 0.53 | 8.67 | 0.30 | 0.70 | 0.15 | 0.77 | 0.43 | 1.03 | 1.43 | 1.43 | 1.33 | 0.29 | 0.67 | 0.57 |
| **GPA03** | VPL Right | 0.55 | 9.34 | 0.31 | 0.74 | 0.16 | 0.80 | 0.45 | 1.06 | 1.46 | 1.46 | 1.23 | 0.34 | 0.63 | 0.55 |
| **GPA03** | CM Left | 0.57 | 10.03 | 0.32 | 0.75 | 0.17 | 0.82 | 0.46 | 1.08 | 1.40 | 1.40 | 1.29 | 0.30 | 0.68 | 0.58 |
| **GPA03** | CM Right | 0.58 | 10.38 | 0.32 | 0.77 | 0.17 | 0.83 | 0.46 | 1.10 | 1.41 | 1.33 | 1.41 | 0.37 | 0.68 | 0.57 |
| **GPA05** | Unf Left | 0.05 | 0.08 | 0.03 | 0.06 | 0.00 | 0.43 | 0.24 | 0.57 | 1.00 | 0.92 | 1.00 | 0.21 | 0.40 | 0.35 |
| **GPA05** | Unf Right | 0.03 | 0.03 | 0.02 | 0.04 | 0.01 | 0.52 | 0.29 | 0.69 | 1.06 | 1.06 | 1.03 | 0.21 | 0.42 | 0.36 |
| **GPA05** | VPL Left | 0.28 | 2.42 | 0.16 | 0.37 | 0.05 | 0.52 | 0.29 | 0.69 | 1.35 | 1.35 | 1.01 | 0.26 | 0.42 | 0.32 |
| **GPA05** | VPL Right | 0.29 | 2.60 | 0.16 | 0.39 | 0.05 | 0.42 | 0.23 | 0.55 | 1.06 | 1.01 | 1.06 | 0.24 | 0.48 | 0.40 |
| **GPA05** | CM Left | 0.33 | 3.36 | 0.18 | 0.44 | 0.06 | 0.47 | 0.26 | 0.62 | 1.03 | 0.99 | 1.03 | 0.22 | 0.39 | 0.33 |
| **GPA05** | CM Right | 0.30 | 2.78 | 0.17 | 0.40 | 0.06 | 0.44 | 0.25 | 0.58 | 1.02 | 0.90 | 1.02 | 0.21 | 0.43 | 0.35 |
| **GPA06** | CM Left | 0.55 | 9.34 | 0.31 | 0.73 | 0.15 | 0.78 | 0.43 | 1.03 | 1.30 | 1.25 | 1.30 | 0.35 | 0.66 | 0.54 |
| **GPA06** | CM Right | 0.58 | 10.38 | 0.33 | 0.78 | 0.17 | 0.83 | 0.47 | 1.11 | 1.40 | 1.40 | 1.30 | 0.37 | 0.70 | 0.59 |
| **GPA08** | Unf Left | 0.09 | 0.25 | 0.05 | 0.12 | 0.01 | 0.54 | 0.30 | 0.72 | 1.29 | 1.29 | 1.24 | 0.36 | 0.59 | 0.52 |
| **GPA08** | Unf Right | 0.06 | 0.11 | 0.03 | 0.08 | 0.01 | 0.55 | 0.31 | 0.73 | 1.33 | 1.33 | 1.29 | 0.34 | 0.71 | 0.60 |
| **GPA08** | VPL Left | 0.53 | 8.67 | 0.30 | 0.70 | 0.16 | 0.77 | 0.43 | 1.03 | 1.24 | 1.24 | 1.19 | 0.33 | 0.57 | 0.50 |
| **GPA08** | VPL Right | 0.56 | 9.68 | 0.31 | 0.74 | 0.16 | 0.80 | 0.45 | 1.07 | 1.25 | 1.20 | 1.25 | 0.32 | 0.62 | 0.49 |
| **GPA08** | CM Left | 0.60 | 11.11 | 0.33 | 0.79 | 0.19 | 0.85 | 0.48 | 1.14 | 1.25 | 1.13 | 1.25 | 0.34 | 0.57 | 0.49 |
| **GPA08** | CM Right | 0.60 | 11.11 | 0.33 | 0.79 | 0.19 | 0.85 | 0.48 | 1.14 | 1.30 | 1.21 | 1.30 | 0.32 | 0.63 | 0.51 |
| **GPA09** | Unf Left | 0.09 | 0.25 | 0.05 | 0.11 | 0.01 | 0.58 | 0.32 | 0.77 | 1.36 | 1.35 | 1.36 | 0.35 | 0.58 | 0.47 |
| **GPA09** | Unf Right | 0.06 | 0.11 | 0.04 | 0.09 | 0.02 | 0.64 | 0.36 | 0.85 | 1.38 | 1.38 | 1.26 | 0.34 | 0.59 | 0.50 |
| **GPA09** | VPL Left | 0.69 | 14.69 | 0.38 | 0.91 | 0.25 | 0.99 | 0.55 | 1.32 | 1.42 | 1.42 | 1.34 | 0.36 | 0.56 | 0.49 |
| **GPA09** | VPL Right | 0.68 | 14.27 | 0.38 | 0.90 | 0.24 | 0.98 | 0.55 | 1.30 | 1.39 | 1.24 | 1.39 | 0.33 | 0.55 | 0.49 |
| **GPA09** | CM Left | 0.73 | 16.45 | 0.41 | 0.98 | 0.28 | 1.05 | 0.59 | 1.40 | 1.52 | 1.52 | 1.25 | 0.38 | 0.61 | 0.51 |
| **GPA09** | CM Right | 0.73 | 16.45 | 0.41 | 0.97 | 0.27 | 1.05 | 0.59 | 1.39 | 1.45 | 1.32 | 1.45 | 0.35 | 0.56 | 0.48 |
| **GPA11** | Unf Left | 0.05 | 0.08 | 0.03 | 0.06 | 0.01 | 0.58 | 0.32 | 0.77 | 1.48 | 1.48 | 1.38 | 0.31 | 0.76 | 0.69 |
| **GPA11** | Unf Right | 0.06 | 0.11 | 0.03 | 0.08 | 0.02 | 0.56 | 0.31 | 0.74 | 1.41 | 1.41 | 1.37 | 0.35 | 0.65 | 0.57 |
| **GPA11** | VPL Left | 0.69 | 14.69 | 0.39 | 0.92 | 0.24 | 1.01 | 0.56 | 1.34 | 1.28 | 1.28 | 1.24 | 0.35 | 0.60 | 0.51 |
| **GPA11** | VPL Right | 0.73 | 16.45 | 0.41 | 0.97 | 0.27 | 1.06 | 0.59 | 1.41 | 1.40 | 1.40 | 1.34 | 0.37 | 0.55 | 0.51 |
| **GPA11** | CM Left | 0.76 | 17.83 | 0.43 | 1.02 | 0.29 | 1.10 | 0.61 | 1.46 | 1.37 | 1.37 | 1.36 | 0.39 | 0.61 | 0.52 |
| **GPA11** | CM Right | 0.77 | 18.30 | 0.43 | 1.03 | 0.29 | 1.11 | 0.62 | 1.48 | 1.41 | 1.41 | 1.33 | 0.38 | 0.57 | 0.51 |
| **GPA16** | VPL Left | 0.60 | 11.11 | 0.34 | 0.80 | 0.18 | 0.87 | 0.48 | 1.15 | 1.36 | 1.18 | 1.36 | 0.35 | 0.63 | 0.55 |
| **GPA16** | VPL Right | 0.62 | 11.86 | 0.35 | 0.82 | 0.20 | 0.90 | 0.50 | 1.19 | 1.36 | 1.33 | 1.36 | 0.32 | 0.65 | 0.55 |
| **GPA16** | CM Left | 0.63 | 12.25 | 0.35 | 0.83 | 0.20 | 0.89 | 0.50 | 1.18 | 1.30 | 1.30 | 1.29 | 0.34 | 0.63 | 0.54 |
| **GPA16** | CM Right | 0.64 | 12.64 | 0.36 | 0.86 | 0.20 | 0.91 | 0.51 | 1.22 | 1.39 | 1.23 | 1.39 | 0.32 | 0.66 | 0.54 |
| **GPA17** | Unf Left | 0.05 | 0.08 | 0.03 | 0.07 | 0.01 | 0.51 | 0.28 | 0.67 | 1.57 | 1.41 | 1.57 | 0.29 | 0.63 | 0.53 |
| **GPA17** | Unf Right | 0.05 | 0.08 | 0.03 | 0.07 | 0.01 | 0.79 | 0.44 | 1.05 | 1.39 | 1.26 | 1.39 | 0.36 | 0.60 | 0.54 |
| **GPA17** | VPL Left | 0.56 | 9.68 | 0.31 | 0.74 | 0.16 | 0.81 | 0.45 | 1.07 | 1.33 | 1.21 | 1.33 | 0.31 | 0.53 | 0.49 |
| **GPA17** | VPL Right | 0.57 | 10.03 | 0.32 | 0.76 | 0.16 | 0.82 | 0.46 | 1.09 | 1.45 | 1.27 | 1.45 | 0.33 | 0.59 | 0.57 |
| **GPA17** | CM Left | 0.60 | 11.11 | 0.34 | 0.80 | 0.18 | 0.86 | 0.48 | 1.15 | 1.41 | 1.23 | 1.41 | 0.33 | 0.64 | 0.57 |
| **GPA17** | CM Right | 0.60 | 11.11 | 0.34 | 0.80 | 0.17 | 0.86 | 0.48 | 1.15 | 1.37 | 1.33 | 1.37 | 0.33 | 0.62 | 0.58 |
| **GPA18** | VPL Left | 0.51 | 8.03 | 0.29 | 0.68 | 0.15 | 0.75 | 0.42 | 0.99 | 1.33 | 1.33 | 1.27 | 0.32 | 0.68 | 0.52 |
| **GPA18** | VPL Right | 0.52 | 8.35 | 0.29 | 0.70 | 0.15 | 0.76 | 0.43 | 1.01 | 1.27 | 1.27 | 1.27 | 0.33 | 0.70 | 0.55 |
| **GPA19** | Unf Left | 0.08 | 0.20 | 0.04 | 0.11 | 0.01 | 1.01 | 0.56 | 1.34 | 1.65 | 1.64 | 1.65 | 0.38 | 0.74 | 0.53 |
| **GPA19** | Unf Right | 0.10 | 0.31 | 0.06 | 0.14 | 0.02 | 0.85 | 0.48 | 1.13 | 1.57 | 1.57 | 1.41 | 0.41 | 0.59 | 0.52 |
| **GPA19** | VPL Left | 0.61 | 11.48 | 0.34 | 0.81 | 0.19 | 0.88 | 0.49 | 1.17 | 1.64 | 1.64 | 1.26 | 0.36 | 0.67 | 0.58 |
| **GPA19** | VPL Right | 0.65 | 13.04 | 0.36 | 0.86 | 0.21 | 0.93 | 0.52 | 1.23 | 1.41 | 1.41 | 1.39 | 0.33 | 0.59 | 0.54 |
| **GPA19** | CM Left | 0.68 | 14.27 | 0.38 | 0.91 | 0.23 | 0.96 | 0.54 | 1.28 | 1.51 | 1.51 | 1.37 | 0.33 | 0.65 | 0.54 |
| **GPA19** | CM Right | 0.65 | 13.04 | 0.36 | 0.86 | 0.20 | 0.92 | 0.51 | 1.22 | 1.57 | 1.34 | 1.57 | 0.33 | 0.54 | 0.52 |
| **GPA20** | Unf Left | 0.06 | 0.11 | 0.03 | 0.08 | 0.01 | 0.58 | 0.32 | 0.77 | 1.30 | 1.30 | 1.27 | 0.33 | 0.66 | 0.54 |
| **GPA20** | Unf Right | 0.18 | 1.00 | 0.10 | 0.24 | 0.03 | 0.84 | 0.47 | 1.12 | 1.39 | 1.27 | 1.39 | 0.36 | 0.59 | 0.53 |
| **GPA20** | VPL Left | 0.66 | 13.44 | 0.37 | 0.88 | 0.22 | 1.04 | 0.58 | 1.38 | 1.40 | 1.40 | 1.36 | 0.37 | 0.59 | 0.53 |
| **GPA20** | VPL Right | 0.66 | 13.44 | 0.37 | 0.88 | 0.23 | 0.95 | 0.53 | 1.27 | 1.39 | 1.35 | 1.39 | 0.33 | 0.57 | 0.53 |
| **GPA20** | CM Left | 0.70 | 15.12 | 0.39 | 0.93 | 0.24 | 1.02 | 0.57 | 1.35 | 1.33 | 1.30 | 1.33 | 0.40 | 0.59 | 0.53 |
| **GPA20** | CM Right | 0.69 | 14.69 | 0.38 | 0.91 | 0.24 | 0.99 | 0.55 | 1.31 | 1.37 | 1.28 | 1.37 | 0.37 | 0.56 | 0.50 |
| **GPA22** | Unf Left | 0.07 | 0.15 | 0.04 | 0.09 | 0.01 | 0.47 | 0.26 | 0.62 | 1.61 | 1.61 | 1.52 | 0.34 | 0.72 | 0.62 |
| **GPA22** | Unf Right | 0.08 | 0.20 | 0.04 | 0.10 | 0.01 | 0.48 | 0.27 | 0.63 | 1.25 | 1.17 | 1.25 | 0.30 | 0.58 | 0.51 |
| **GPA22** | VPL Left | 0.47 | 6.82 | 0.26 | 0.62 | 0.11 | 0.67 | 0.37 | 0.89 | 1.60 | 1.19 | 1.60 | 0.33 | 0.66 | 0.56 |
| **GPA22** | VPL Right | 0.51 | 8.03 | 0.29 | 0.68 | 0.14 | 0.73 | 0.41 | 0.98 | 1.41 | 1.41 | 1.38 | 0.38 | 0.78 | 0.59 |
| **GPA22** | CM Left | 0.54 | 9.00 | 0.30 | 0.72 | 0.15 | 0.76 | 0.43 | 1.01 | 1.35 | 1.35 | 1.29 | 0.37 | 0.65 | 0.55 |
| **GPA22** | CM Right | 0.55 | 9.34 | 0.31 | 0.73 | 0.16 | 0.78 | 0.44 | 1.04 | 1.42 | 1.38 | 1.42 | 0.39 | 0.76 | 0.57 |
| **GPA23** | Unf Left | 0.11 | 0.37 | 0.06 | 0.15 | 0.01 | 1.05 | 0.59 | 1.39 | 1.52 | 1.52 | 1.40 | 0.41 | 0.74 | 0.61 |
| **GPA23** | Unf Right | 0.04 | 0.05 | 0.02 | 0.05 | 0.00 | 1.07 | 0.60 | 1.43 | 1.44 | 1.44 | 1.44 | 0.33 | 0.74 | 0.66 |
| **GPA23** | VPL Left | 0.31 | 2.97 | 0.17 | 0.41 | 0.06 | 0.57 | 0.32 | 0.76 | 1.51 | 1.51 | 1.45 | 0.36 | 0.73 | 0.59 |
| **GPA23** | VPL Right | 0.39 | 4.69 | 0.22 | 0.52 | 0.08 | 0.64 | 0.36 | 0.85 | 1.64 | 1.64 | 1.41 | 0.37 | 0.84 | 0.70 |
| **GPA23** | CM Left | 0.36 | 4.00 | 0.20 | 0.48 | 0.07 | 0.58 | 0.33 | 0.78 | 1.65 | 1.43 | 1.65 | 0.40 | 0.85 | 0.67 |
| **GPA23** | CM Right | 0.41 | 5.19 | 0.23 | 0.55 | 0.09 | 0.60 | 0.33 | 0.79 | 1.57 | 1.57 | 1.44 | 0.35 | 0.81 | 0.68 |
| **GPA24** | Unf Left | 0.03 | 0.03 | 0.02 | 0.04 | 0.01 | 0.58 | 0.32 | 0.77 | 1.36 | 1.36 | 1.29 | 0.31 | 0.55 | 0.50 |
| **GPA24** | Unf Right | 0.05 | 0.07 | 0.03 | 0.06 | 0.01 | 0.88 | 0.49 | 1.18 | 1.62 | 1.46 | 1.62 | 0.33 | 0.64 | 0.52 |
| **GPA24** | VPL Left | 0.27 | 2.24 | 0.15 | 0.36 | 0.04 | 0.58 | 0.32 | 0.77 | 1.81 | 1.81 | 1.32 | 0.35 | 0.64 | 0.53 |
| **GPA24** | VPL Right | 0.29 | 2.61 | 0.16 | 0.39 | 0.05 | 0.54 | 0.30 | 0.72 | 1.42 | 1.42 | 1.37 | 0.33 | 0.69 | 0.63 |
| **GPA24** | CM Left | 0.28 | 2.45 | 0.16 | 0.37 | 0.05 | 0.72 | 0.40 | 0.96 | 1.85 | 1.85 | 1.29 | 0.34 | 0.61 | 0.53 |
| **GPA24** | CM Right | 0.28 | 2.40 | 0.16 | 0.37 | 0.04 | 0.69 | 0.39 | 0.92 | 1.62 | 1.62 | 1.44 | 0.29 | 0.58 | 0.49 |
| **GPA25** | Unf Left | 0.08 | 0.20 | 0.04 | 0.10 | 0.02 | 0.94 | 0.53 | 1.26 | 1.66 | 1.66 | 1.32 | 0.46 | 0.70 | 0.54 |
| **GPA25** | Unf Right | 0.13 | 0.52 | 0.08 | 0.18 | 0.02 | 0.87 | 0.49 | 1.16 | 1.35 | 1.35 | 1.32 | 0.44 | 0.59 | 0.50 |
| **GPA25** | VPL Left | 0.70 | 15.12 | 0.39 | 0.93 | 0.24 | 1.14 | 0.64 | 1.51 | 1.40 | 1.40 | 1.22 | 0.36 | 0.58 | 0.48 |
| **GPA25** | VPL Right | 0.76 | 17.83 | 0.42 | 1.00 | 0.27 | 1.08 | 0.61 | 1.44 | 1.50 | 1.50 | 1.24 | 0.46 | 0.74 | 0.53 |
| **GPA25** | CM Left | 0.78 | 18.78 | 0.44 | 1.04 | 0.29 | 1.12 | 0.63 | 1.49 | 1.39 | 1.39 | 1.19 | 0.34 | 0.57 | 0.48 |
| **GPA25** | CM Right | 0.81 | 20.25 | 0.45 | 1.08 | 0.31 | 1.15 | 0.65 | 1.54 | 1.35 | 1.35 | 1.35 | 0.36 | 0.61 | 0.51 |
| **GPA26** | Unf Left | 0.10 | 0.31 | 0.05 | 0.13 | 0.01 | 0.58 | 0.32 | 0.77 | 1.41 | 1.41 | 1.25 | 0.36 | 0.74 | 0.57 |
| **GPA26** | Unf Right | 0.07 | 0.15 | 0.04 | 0.09 | 0.01 | 0.52 | 0.29 | 0.69 | 1.40 | 1.40 | 1.33 | 0.40 | 0.81 | 0.59 |
| **GPA26** | VPL Left | 0.61 | 11.48 | 0.34 | 0.81 | 0.18 | 0.87 | 0.49 | 1.16 | 1.39 | 1.39 | 1.26 | 0.37 | 0.76 | 0.61 |
| **GPA26** | VPL Right | 0.62 | 11.86 | 0.35 | 0.82 | 0.19 | 0.89 | 0.50 | 1.19 | 1.43 | 1.43 | 1.28 | 0.38 | 0.73 | 0.56 |
| **GPA26** | CM Left | 0.67 | 13.85 | 0.38 | 0.90 | 0.21 | 0.95 | 0.53 | 1.27 | 1.39 | 1.39 | 1.26 | 0.37 | 0.69 | 0.56 |
| **GPA26** | CM Right | 0.66 | 13.44 | 0.37 | 0.88 | 0.21 | 0.96 | 0.54 | 1.27 | 1.45 | 1.45 | 1.31 | 0.38 | 0.73 | 0.57 |
| **GPA28** | Unf Left | 0.08 | 0.20 | 0.05 | 0.11 | 0.01 | 0.56 | 0.31 | 0.74 | 1.33 | 1.33 | 1.26 | 0.29 | 0.56 | 0.47 |
| **GPA28** | Unf Right | 0.05 | 0.08 | 0.03 | 0.06 | 0.01 | 0.46 | 0.26 | 0.61 | 1.62 | 1.62 | 1.37 | 0.33 | 0.61 | 0.54 |
| **GPA28** | VPL Left | 0.55 | 9.34 | 0.31 | 0.73 | 0.16 | 0.80 | 0.45 | 1.07 | 1.48 | 1.48 | 1.37 | 0.33 | 0.72 | 0.60 |
| **GPA28** | VPL Right | 0.57 | 10.03 | 0.32 | 0.76 | 0.17 | 0.82 | 0.46 | 1.08 | 1.47 | 1.44 | 1.47 | 0.33 | 0.64 | 0.56 |
| **GPA29** | Unf Left | 0.07 | 0.15 | 0.04 | 0.10 | 0.01 | 0.90 | 0.50 | 1.19 | 1.55 | 1.55 | 1.38 | 0.36 | 0.57 | 0.50 |
| **GPA29** | Unf Right | 0.07 | 0.15 | 0.04 | 0.09 | 0.01 | 1.12 | 0.63 | 1.50 | 1.43 | 1.31 | 1.43 | 0.34 | 0.56 | 0.48 |
| **GPA29** | VPL Left | 0.38 | 4.46 | 0.21 | 0.51 | 0.08 | 0.87 | 0.48 | 1.15 | 1.69 | 1.69 | 1.58 | 0.33 | 0.62 | 0.54 |
| **GPA29** | VPL Right | 0.35 | 3.78 | 0.20 | 0.47 | 0.07 | 0.81 | 0.45 | 1.08 | 1.49 | 1.49 | 1.30 | 0.36 | 0.61 | 0.51 |
| **GPA29** | CM Left | 0.40 | 4.94 | 0.23 | 0.54 | 0.10 | 0.89 | 0.50 | 1.19 | 1.65 | 1.65 | 1.55 | 0.33 | 0.60 | 0.51 |
| **GPA29** | CM Right | 0.36 | 4.00 | 0.20 | 0.48 | 0.09 | 0.85 | 0.48 | 1.13 | 1.61 | 1.61 | 1.41 | 0.36 | 0.60 | 0.53 |
| **GPA33** | Unf Left | 0.10 | 0.31 | 0.06 | 0.14 | 0.01 | 0.50 | 0.28 | 0.67 | 1.54 | 1.49 | 1.54 | 0.33 | 0.66 | 0.60 |
| **GPA33** | Unf Right | 0.03 | 0.03 | 0.02 | 0.04 | 0.01 | 0.60 | 0.34 | 0.80 | 1.34 | 1.34 | 1.23 | 0.31 | 0.64 | 0.53 |
| **GPA33** | VPL Left | 0.55 | 9.34 | 0.31 | 0.73 | 0.17 | 0.80 | 0.45 | 1.06 | 1.38 | 1.38 | 1.35 | 0.35 | 0.60 | 0.50 |
| **GPA33** | VPL Right | 0.54 | 9.00 | 0.30 | 0.72 | 0.16 | 0.78 | 0.44 | 1.04 | 1.55 | 1.55 | 1.25 | 0.32 | 0.67 | 0.57 |
| **GPA33** | CM Left | 0.56 | 9.68 | 0.31 | 0.75 | 0.18 | 0.81 | 0.45 | 1.07 | 1.35 | 1.35 | 1.29 | 0.35 | 0.62 | 0.52 |
| **GPA33** | CM Right | 0.56 | 9.68 | 0.31 | 0.74 | 0.17 | 0.80 | 0.45 | 1.07 | 1.43 | 1.43 | 1.35 | 0.32 | 0.64 | 0.54 |
| **GPA34** | Unf Left | 0.04 | 0.05 | 0.02 | 0.05 | 0.01 | 0.90 | 0.50 | 1.20 | 1.39 | 1.21 | 1.39 | 0.36 | 0.63 | 0.54 |
| **GPA34** | Unf Right | 0.09 | 0.25 | 0.05 | 0.12 | 0.01 | 0.85 | 0.48 | 1.14 | 1.57 | 1.57 | 1.47 | 0.41 | 0.73 | 0.62 |
| **GPA34** | VPL Left | 0.44 | 5.98 | 0.24 | 0.58 | 0.10 | 0.64 | 0.36 | 0.86 | 1.32 | 1.32 | 1.31 | 0.35 | 0.66 | 0.56 |
| **GPA34** | VPL Right | 0.45 | 6.25 | 0.25 | 0.60 | 0.11 | 0.68 | 0.38 | 0.90 | 1.41 | 1.41 | 1.37 | 0.35 | 0.58 | 0.51 |
| **GPA34** | CM Left | 0.48 | 7.11 | 0.27 | 0.64 | 0.12 | 0.72 | 0.40 | 0.96 | 1.52 | 1.52 | 1.33 | 0.35 | 0.66 | 0.55 |
| **GPA34** | CM Right | 0.48 | 7.11 | 0.27 | 0.64 | 0.12 | 0.76 | 0.43 | 1.01 | 1.47 | 1.47 | 1.24 | 0.37 | 0.66 | 0.55 |
| **GPA37** | Unf Left | 0.08 | 0.20 | 0.05 | 0.11 | 0.01 | 0.71 | 0.40 | 0.94 | 1.27 | 1.27 | 1.22 | 0.59 | 0.72 | 0.59 |
| **GPA37** | Unf Right | 0.05 | 0.08 | 0.03 | 0.07 | 0.01 | 0.83 | 0.46 | 1.10 | 1.32 | 1.21 | 1.32 | 0.45 | 0.64 | 0.54 |
| **GPA37** | VPL Left | 0.61 | 11.48 | 0.34 | 0.81 | 0.20 | 0.90 | 0.50 | 1.19 | 1.30 | 1.23 | 1.30 | 0.41 | 0.60 | 0.50 |
| **GPA37** | VPL Right | 0.60 | 11.11 | 0.33 | 0.79 | 0.18 | 0.85 | 0.48 | 1.13 | 1.25 | 1.25 | 1.22 | 0.48 | 0.72 | 0.56 |
| **GPA37** | CM Left | 0.64 | 12.64 | 0.36 | 0.85 | 0.21 | 0.92 | 0.52 | 1.23 | 1.34 | 1.33 | 1.34 | 0.40 | 0.60 | 0.54 |
| **GPA37** | CM Right | 0.62 | 11.86 | 0.35 | 0.82 | 0.19 | 0.88 | 0.49 | 1.17 | 1.31 | 1.31 | 1.24 | 0.49 | 0.68 | 0.55 |
| **GPA38** | Unf Left | 0.10 | 0.31 | 0.05 | 0.13 | 0.01 | 0.60 | 0.34 | 0.80 | 1.28 | 1.28 | 1.27 | 0.37 | 0.60 | 0.53 |
| **GPA38** | Unf Right | 0.05 | 0.08 | 0.03 | 0.07 | 0.01 | 0.58 | 0.32 | 0.77 | 1.47 | 1.42 | 1.47 | 0.34 | 0.55 | 0.51 |
| **GPA38** | VPL Left | 0.53 | 8.67 | 0.30 | 0.71 | 0.16 | 0.78 | 0.44 | 1.04 | 1.43 | 1.28 | 1.43 | 0.36 | 0.53 | 0.46 |
| **GPA38** | VPL Right | 0.58 | 10.38 | 0.33 | 0.77 | 0.18 | 0.84 | 0.47 | 1.11 | 1.37 | 1.25 | 1.37 | 0.34 | 0.55 | 0.48 |
| **GPA38** | CM Left | 0.59 | 10.74 | 0.33 | 0.78 | 0.18 | 0.86 | 0.48 | 1.14 | 1.39 | 1.15 | 1.39 | 0.38 | 0.53 | 0.46 |
| **GPA38** | CM Right | 0.62 | 11.86 | 0.35 | 0.82 | 0.19 | 0.88 | 0.50 | 1.18 | 1.25 | 1.18 | 1.25 | 0.33 | 0.51 | 0.44 |
| **GPA39** | Unf Left | 0.09 | 0.25 | 0.05 | 0.11 | 0.02 | 0.66 | 0.37 | 0.88 | 1.43 | 1.43 | 1.32 | 0.34 | 0.59 | 0.51 |
| **GPA39** | Unf Right | 0.05 | 0.08 | 0.03 | 0.07 | 0.01 | 0.51 | 0.29 | 0.68 | 1.28 | 1.28 | 1.27 | 0.33 | 0.74 | 0.63 |
| **GPA39** | VPL Left | 0.43 | 5.71 | 0.24 | 0.57 | 0.10 | 0.61 | 0.34 | 0.81 | 1.27 | 1.24 | 1.27 | 0.34 | 0.63 | 0.55 |
| **GPA39** | VPL Right | 0.39 | 4.69 | 0.22 | 0.52 | 0.09 | 0.55 | 0.31 | 0.73 | 1.29 | 1.29 | 1.29 | 0.40 | 0.74 | 0.59 |
| **GPA39** | CM Left | 0.44 | 5.98 | 0.25 | 0.59 | 0.15 | 0.63 | 0.35 | 0.83 | 1.42 | 1.42 | 1.34 | 0.35 | 0.62 | 0.57 |
| **GPA39** | CM Right | 0.41 | 5.19 | 0.23 | 0.54 | 0.15 | 0.57 | 0.32 | 0.76 | 1.39 | 1.39 | 1.37 | 0.43 | 0.79 | 0.62 |
| **GPA41** | Unf Left | 0.11 | 0.37 | 0.06 | 0.15 | 0.02 | 0.58 | 0.33 | 0.78 | 1.64 | 1.64 | 1.30 | 0.36 | 0.77 | 0.63 |
| **GPA41** | Unf Right | 0.04 | 0.05 | 0.02 | 0.05 | 0.01 | 0.46 | 0.26 | 0.61 | 1.31 | 1.31 | 1.23 | 0.35 | 0.66 | 0.55 |
| **GPA41** | VPL Left | 0.40 | 4.94 | 0.22 | 0.53 | 0.08 | 0.58 | 0.32 | 0.77 | 1.44 | 1.44 | 1.25 | 0.35 | 0.64 | 0.57 |
| **GPA41** | VPL Right | 0.40 | 4.94 | 0.22 | 0.53 | 0.08 | 0.56 | 0.32 | 0.75 | 1.56 | 1.56 | 1.25 | 0.37 | 0.64 | 0.57 |
| **GPA41** | CM Left | 0.43 | 5.71 | 0.24 | 0.58 | 0.11 | 0.62 | 0.35 | 0.82 | 1.42 | 1.42 | 1.21 | 0.36 | 0.66 | 0.56 |
| **GPA41** | CM Right | 0.41 | 5.19 | 0.23 | 0.55 | 0.10 | 0.61 | 0.34 | 0.81 | 1.48 | 1.48 | 1.24 | 0.36 | 0.63 | 0.54 |
| **GPA42** | Unf Left | 0.03 | 0.03 | 0.02 | 0.04 | 0.00 | 0.98 | 0.55 | 1.31 | 1.63 | 1.43 | 1.63 | 0.38 | 0.60 | 0.50 |
| **GPA42** | Unf Right | 0.04 | 0.05 | 0.02 | 0.05 | 0.00 | 0.83 | 0.46 | 1.10 | 1.41 | 1.32 | 1.41 | 0.40 | 0.61 | 0.53 |
| **GPA42** | VPL Left | 0.38 | 4.46 | 0.21 | 0.50 | 0.08 | 0.63 | 0.35 | 0.83 | 1.80 | 1.80 | 1.36 | 0.35 | 0.67 | 0.58 |
| **GPA42** | VPL Right | 0.34 | 3.57 | 0.19 | 0.45 | 0.07 | 0.83 | 0.46 | 1.10 | 1.56 | 1.56 | 1.33 | 0.40 | 0.70 | 0.55 |
| **GPA42** | CM Left | 0.40 | 5.06 | 0.23 | 0.54 | 0.09 | 0.64 | 0.36 | 0.85 | 1.71 | 1.71 | 1.36 | 0.36 | 0.78 | 0.67 |
| **GPA42** | CM Right | 0.38 | 4.51 | 0.21 | 0.51 | 0.08 | 0.81 | 0.45 | 1.08 | 1.51 | 1.51 | 1.40 | 0.40 | 0.67 | 0.58 |
| **GPA51** | Unf Left | 0.11 | 0.37 | 0.06 | 0.15 | 0.01 | 0.80 | 0.45 | 1.06 | 1.46 | 1.46 | 1.35 | 0.37 | 0.59 | 0.50 |
| **GPA51** | Unf Right | 0.07 | 0.15 | 0.04 | 0.10 | 0.01 | 0.62 | 0.34 | 0.82 | 1.57 | 1.57 | 1.39 | 0.37 | 0.69 | 0.61 |
| **GPA51** | VPL Left | 0.42 | 5.44 | 0.24 | 0.56 | 0.12 | 0.64 | 0.36 | 0.85 | 1.45 | 1.45 | 1.28 | 0.35 | 0.59 | 0.47 |
| **GPA51** | VPL Right | 0.51 | 8.03 | 0.29 | 0.68 | 0.14 | 0.73 | 0.41 | 0.98 | 1.40 | 1.40 | 1.35 | 0.36 | 0.58 | 0.49 |
| **GPA51** | CM Left | 0.48 | 7.11 | 0.27 | 0.64 | 0.15 | 0.73 | 0.41 | 0.97 | 1.45 | 1.45 | 1.24 | 0.37 | 0.62 | 0.52 |
| **GPA51** | CM Right | 0.52 | 8.35 | 0.29 | 0.69 | 0.15 | 0.75 | 0.42 | 1.00 | 1.34 | 1.34 | 1.31 | 0.33 | 0.56 | 0.48 |
| **GPA52** | Unf Left | 0.04 | 0.05 | 0.02 | 0.05 | 0.01 | 0.64 | 0.36 | 0.85 | 1.44 | 1.44 | 1.37 | 0.36 | 0.61 | 0.52 |
| **GPA52** | Unf Right | 0.05 | 0.08 | 0.03 | 0.06 | 0.01 | 0.65 | 0.37 | 0.87 | 1.54 | 1.54 | 1.39 | 0.35 | 0.78 | 0.63 |
| **GPA52** | VPL Left | 0.36 | 4.00 | 0.20 | 0.48 | 0.08 | 0.63 | 0.35 | 0.84 | 1.62 | 1.45 | 1.62 | 0.30 | 0.70 | 0.57 |
| **GPA52** | VPL Right | 0.40 | 4.94 | 0.23 | 0.54 | 0.09 | 0.70 | 0.39 | 0.93 | 1.63 | 1.42 | 1.63 | 0.31 | 0.61 | 0.53 |
| **GPA52** | CM Left | 0.44 | 5.98 | 0.25 | 0.59 | 0.11 | 0.64 | 0.36 | 0.86 | 1.61 | 1.48 | 1.61 | 0.28 | 0.63 | 0.55 |
| **GPA52** | CM Right | 0.48 | 7.11 | 0.27 | 0.64 | 0.12 | 0.70 | 0.39 | 0.93 | 1.45 | 1.44 | 1.45 | 0.30 | 0.58 | 0.50 |
| **GPA54** | Unf Left | 0.04 | 0.05 | 0.02 | 0.06 | 0.01 | 1.39 | 0.78 | 1.85 | 1.55 | 1.46 | 1.55 | 0.41 | 0.59 | 0.53 |
| **GPA54** | Unf Right | 0.05 | 0.08 | 0.03 | 0.06 | 0.00 | 0.77 | 0.43 | 1.03 | 1.39 | 1.30 | 1.39 | 0.33 | 0.59 | 0.51 |
| **GPA54** | VPL Left | 0.34 | 3.57 | 0.19 | 0.45 | 0.07 | 1.06 | 0.59 | 1.40 | 1.37 | 1.37 | 1.33 | 0.31 | 0.67 | 0.55 |
| **GPA54** | VPL Right | 0.37 | 4.23 | 0.21 | 0.49 | 0.08 | 0.75 | 0.42 | 1.00 | 1.44 | 1.36 | 1.44 | 0.31 | 0.60 | 0.50 |
| **GPA54** | CM Left | 0.38 | 4.46 | 0.21 | 0.50 | 0.08 | 0.69 | 0.38 | 0.91 | 1.42 | 1.42 | 1.37 | 0.32 | 0.70 | 0.53 |
| **GPA54** | CM Right | 0.39 | 4.69 | 0.22 | 0.52 | 0.08 | 0.74 | 0.42 | 0.99 | 1.40 | 1.32 | 1.40 | 0.32 | 0.68 | 0.54 |
| **GPA56** | Unf Left | 0.10 | 0.31 | 0.06 | 0.13 | 0.01 | 0.56 | 0.32 | 0.75 | 1.35 | 1.35 | 1.29 | 0.37 | 0.67 | 0.57 |
| **GPA56** | Unf Right | 0.05 | 0.08 | 0.03 | 0.07 | 0.01 | 0.47 | 0.27 | 0.63 | 1.41 | 1.38 | 1.41 | 0.35 | 0.70 | 0.57 |
| **GPA56** | VPL Left | 0.48 | 7.11 | 0.27 | 0.64 | 0.12 | 0.69 | 0.39 | 0.92 | 1.40 | 1.40 | 1.35 | 0.37 | 0.69 | 0.58 |
| **GPA56** | VPL Right | 0.46 | 6.53 | 0.26 | 0.61 | 0.11 | 0.66 | 0.37 | 0.87 | 1.61 | 1.61 | 1.42 | 0.35 | 0.76 | 0.61 |
| **GPA56** | CM Left | 0.50 | 7.72 | 0.28 | 0.67 | 0.13 | 0.71 | 0.40 | 0.95 | 1.33 | 1.33 | 1.25 | 0.38 | 0.68 | 0.57 |
| **GPA56** | CM Right | 0.48 | 7.11 | 0.27 | 0.64 | 0.12 | 0.68 | 0.38 | 0.90 | 1.68 | 1.68 | 1.64 | 0.35 | 0.69 | 0.63 |
| **GPA57** | Unf Left | 0.07 | 0.16 | 0.04 | 0.10 | 0.01 | 1.13 | 0.63 | 1.51 | 1.59 | 1.59 | 1.52 | 0.41 | 0.58 | 0.51 |
| **GPA57** | Unf Right | 0.09 | 0.26 | 0.05 | 0.12 | 0.01 | 0.83 | 0.47 | 1.11 | 1.79 | 1.79 | 1.49 | 0.34 | 0.89 | 0.71 |
| **GPA57** | VPL Left | 0.49 | 7.38 | 0.27 | 0.65 | 0.14 | 0.73 | 0.41 | 0.97 | 1.60 | 1.60 | 1.33 | 0.32 | 0.62 | 0.54 |
| **GPA57** | VPL Right | 0.52 | 8.47 | 0.29 | 0.70 | 0.14 | 1.21 | 0.68 | 1.61 | 1.50 | 1.50 | 1.44 | 0.38 | 0.76 | 0.58 |
| **GPA57** | CM Left | 0.55 | 9.44 | 0.31 | 0.74 | 0.16 | 0.91 | 0.51 | 1.21 | 1.54 | 1.54 | 1.46 | 0.43 | 0.62 | 0.51 |
| **GPA57** | CM Right | 0.56 | 9.75 | 0.31 | 0.75 | 0.16 | 0.87 | 0.49 | 1.16 | 1.52 | 1.52 | 1.44 | 0.34 | 0.60 | 0.52 |
| **GPA60** | Unf Left | 0.03 | 0.03 | 0.02 | 0.05 | 0.01 | 0.42 | 0.24 | 0.56 | 1.44 | 1.44 | 1.31 | 0.29 | 0.62 | 0.52 |
| **GPA60** | Unf Right | 0.08 | 0.20 | 0.05 | 0.11 | 0.01 | 0.68 | 0.38 | 0.91 | 1.38 | 1.38 | 1.31 | 0.32 | 0.62 | 0.55 |
| **GPA60** | VPL Left | 0.32 | 3.16 | 0.18 | 0.43 | 0.07 | 0.55 | 0.31 | 0.74 | 1.46 | 1.46 | 1.45 | 0.29 | 0.56 | 0.47 |
| **GPA60** | VPL Right | 0.34 | 3.57 | 0.19 | 0.45 | 0.07 | 0.50 | 0.28 | 0.66 | 1.70 | 1.70 | 1.55 | 0.27 | 0.62 | 0.51 |
| **GPA60** | CM Left | 0.39 | 4.69 | 0.22 | 0.52 | 0.09 | 0.59 | 0.33 | 0.78 | 1.46 | 1.46 | 1.38 | 0.30 | 0.58 | 0.49 |
| **GPA60** | CM Right | 0.37 | 4.23 | 0.21 | 0.49 | 0.08 | 0.54 | 0.31 | 0.72 | 1.54 | 1.54 | 1.31 | 0.26 | 0.60 | 0.52 |
| **GPA61** | Unf Left | 0.07 | 0.15 | 0.04 | 0.09 | 0.01 | 0.80 | 0.45 | 1.07 | 1.37 | 1.24 | 1.37 | 0.37 | 0.57 | 0.50 |
| **GPA61** | Unf Right | 0.06 | 0.11 | 0.03 | 0.08 | 0.01 | 1.20 | 0.67 | 1.59 | 1.41 | 1.41 | 1.36 | 0.35 | 0.60 | 0.52 |
| **GPA61** | VPL Left | 0.42 | 5.44 | 0.24 | 0.56 | 0.10 | 0.99 | 0.56 | 1.32 | 1.36 | 1.36 | 1.26 | 0.36 | 0.61 | 0.52 |
| **GPA61** | VPL Right | 0.47 | 6.82 | 0.26 | 0.63 | 0.12 | 0.99 | 0.56 | 1.32 | 1.40 | 1.40 | 1.30 | 0.35 | 0.70 | 0.61 |
| **GPA61** | CM Left | 0.48 | 7.11 | 0.27 | 0.64 | 0.12 | 0.94 | 0.53 | 1.25 | 1.50 | 1.50 | 1.24 | 0.35 | 0.68 | 0.56 |
| **GPA61** | CM Right | 0.51 | 8.03 | 0.28 | 0.67 | 0.14 | 1.04 | 0.58 | 1.38 | 1.45 | 1.45 | 1.35 | 0.35 | 0.82 | 0.65 |
| **GPA62** | Unf Left | 0.04 | 0.05 | 0.02 | 0.05 | 0.01 | 0.50 | 0.28 | 0.66 | 1.40 | 1.38 | 1.40 | 0.34 | 0.69 | 0.57 |
| **GPA62** | Unf Right | 0.06 | 0.11 | 0.03 | 0.08 | 0.01 | 0.49 | 0.28 | 0.66 | 1.44 | 1.44 | 1.36 | 0.33 | 0.62 | 0.55 |
| **GPA62** | VPL Left | 0.36 | 4.00 | 0.20 | 0.48 | 0.07 | 0.52 | 0.29 | 0.69 | 1.38 | 1.38 | 1.26 | 0.36 | 0.60 | 0.54 |
| **GPA62** | VPL Right | 0.36 | 4.00 | 0.20 | 0.48 | 0.07 | 0.52 | 0.29 | 0.69 | 1.38 | 1.38 | 1.38 | 0.32 | 0.65 | 0.60 |
| **GPA62** | CM Left | 0.42 | 5.44 | 0.23 | 0.56 | 0.09 | 0.59 | 0.33 | 0.79 | 1.47 | 1.47 | 1.42 | 0.34 | 0.59 | 0.53 |
| **GPA62** | CM Right | 0.39 | 4.69 | 0.22 | 0.52 | 0.09 | 0.56 | 0.31 | 0.74 | 1.49 | 1.29 | 1.49 | 0.31 | 0.67 | 0.60 |

Per-participant, per-hemisphere simulated acoustic and thermal estimates for each stimulation condition. CM, centromedian thalamic nucleus; VPL, ventral posterolateral thalamic nucleus; Unf, unfocused; ISPPA, spatial-peak pulse-average intensity; MI, mechanical index; TR, temperature rise. 5th and 95th percentiles are across the simulation uncertainty distribution. All expected acoustic outputs were within ITRUSST safety guidelines.

**Supplemental Table 2.**
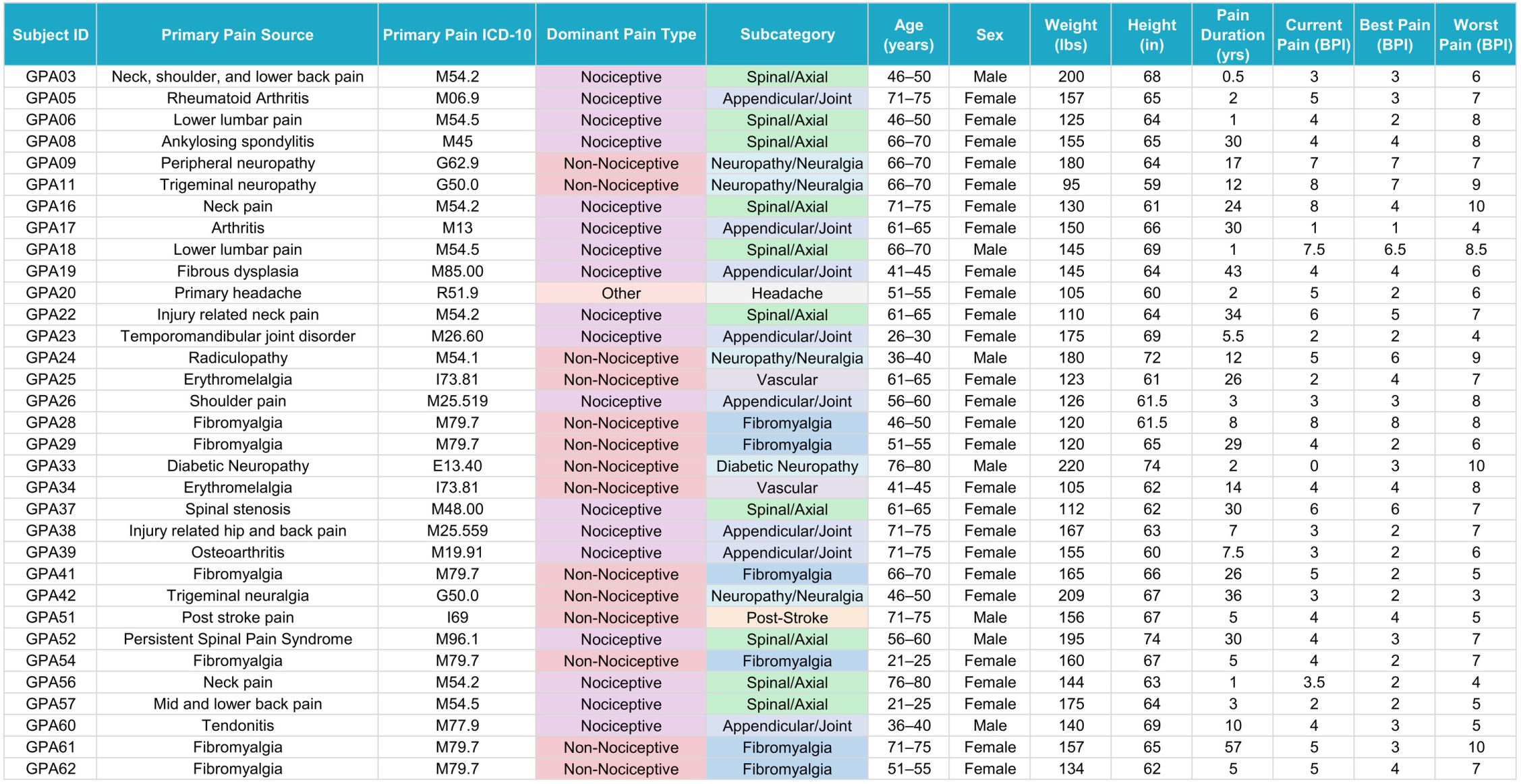
Subject primary pain source, ICD-10 pain category, dominant pain type, pain subcategory, patient demographics and NRS pain scales as captured at patient enrollment.

| **Subject ID** | **Primary Pain Source** | **Primary Pain ICD-10** | **Dominant Pain Type** | **Subcategory** | **Age (years)** | **Sex** | **Weight (lbs)** | **Height (in)** | **Pain Duration (yrs)** | **Current Pain (BPI)** | **Best Pain (BPI)** | **Worst Pain (BPI)** |
|---|---|---|---|---|---|---|---|---|---|---|---|---|
| GPA03 | Neck, shoulder, and lower back pain | M54.2 | Nociceptive | Spinal/Axial | 46–50 | Male | 200 | 68 | 0.5 | 3 | 3 | 6 |
| GPA05 | Rheumatoid Arthritis | M06.9 | Nociceptive | Appendicular/Joint | 71–75 | Female | 157 | 65 | 2 | 5 | 3 | 7 |
| GPA06 | Lower lumbar pain | M54.5 | Nociceptive | Spinal/Axial | 46–50 | Female | 125 | 64 | 1 | 4 | 2 | 8 |
| GPA08 | Ankylosing spondylitis | M45 | Nociceptive | Spinal/Axial | 66–70 | Female | 155 | 65 | 30 | 4 | 4 | 8 |
| GPA09 | Peripheral neuropathy | G62.9 | Non-Nociceptive | Neuropathy/Neuralgia | 66–70 | Female | 180 | 64 | 17 | 7 | 7 | 7 |
| GPA11 | Trigeminal neuropathy | G50.0 | Non-Nociceptive | Neuropathy/Neuralgia | 66–70 | Female | 95 | 59 | 12 | 8 | 7 | 9 |
| GPA16 | Neck pain | M54.2 | Nociceptive | Spinal/Axial | 71–75 | Female | 130 | 61 | 24 | 8 | 4 | 10 |
| GPA17 | Arthritis | M13 | Nociceptive | Appendicular/Joint | 61–65 | Female | 150 | 66 | 30 | 1 | 1 | 4 |
| GPA18 | Lower lumbar pain | M54.5 | Nociceptive | Spinal/Axial | 66–70 | Male | 145 | 69 | 1 | 7.5 | 6.5 | 8.5 |
| GPA19 | Fibrous dysplasia | M85.00 | Nociceptive | Appendicular/Joint | 41–45 | Female | 145 | 64 | 43 | 4 | 4 | 6 |
| GPA20 | Primary headache | R51.9 | Other | Headache | 51–55 | Female | 105 | 60 | 2 | 5 | 2 | 6 |
| GPA22 | Injury related neck pain | M54.2 | Nociceptive | Spinal/Axial | 61–65 | Female | 110 | 64 | 34 | 6 | 5 | 7 |
| GPA23 | Temporomandibular joint disorder | M26.60 | Nociceptive | Appendicular/Joint | 26–30 | Female | 175 | 69 | 5.5 | 2 | 2 | 4 |
| GPA24 | Radiculopathy | M54.1 | Non-Nociceptive | Neuropathy/Neuralgia | 36–40 | Male | 180 | 72 | 12 | 5 | 6 | 9 |
| GPA25 | Erythromelalgia | I73.81 | Non-Nociceptive | Vascular | 61–65 | Female | 123 | 61 | 26 | 2 | 4 | 7 |
| GPA26 | Shoulder pain | M25.519 | Nociceptive | Appendicular/Joint | 56–60 | Female | 126 | 61.5 | 3 | 3 | 3 | 8 |
| GPA28 | Fibromyalgia | M79.7 | Non-Nociceptive | Fibromyalgia | 46–50 | Female | 120 | 61.5 | 8 | 8 | 8 | 8 |
| GPA29 | Fibromyalgia | M79.7 | Non-Nociceptive | Fibromyalgia | 51–55 | Female | 120 | 65 | 29 | 4 | 2 | 6 |
| GPA33 | Diabetic Neuropathy | E13.40 | Non-Nociceptive | Diabetic Neuropathy | 76–80 | Male | 220 | 74 | 2 | 0 | 3 | 10 |
| GPA34 | Erythromelalgia | I73.81 | Non-Nociceptive | Vascular | 41–45 | Female | 105 | 62 | 14 | 4 | 4 | 8 |
| GPA37 | Spinal stenosis | M48.00 | Nociceptive | Spinal/Axial | 61–65 | Female | 112 | 62 | 30 | 6 | 6 | 7 |
| GPA38 | Injury related hip and back pain | M25.559 | Nociceptive | Appendicular/Joint | 71–75 | Female | 167 | 63 | 7 | 3 | 2 | 7 |
| GPA39 | Osteoarthritis | M19.91 | Nociceptive | Appendicular/Joint | 71–75 | Female | 155 | 60 | 7.5 | 3 | 2 | 6 |
| GPA41 | Fibromyalgia | M79.7 | Non-Nociceptive | Fibromyalgia | 66–70 | Female | 165 | 66 | 26 | 5 | 2 | 5 |
| GPA42 | Trigeminal neuralgia | G50.0 | Non-Nociceptive | Neuropathy/Neuralgia | 46–50 | Female | 209 | 67 | 36 | 3 | 2 | 3 |
| GPA51 | Post stroke pain | I69 | Non-Nociceptive | Post-Stroke | 71–75 | Male | 156 | 67 | 5 | 4 | 4 | 5 |
| GPA52 | Persistent Spinal Pain Syndrome | M96.1 | Nociceptive | Spinal/Axial | 56–60 | Male | 195 | 74 | 30 | 4 | 3 | 7 |
| GPA54 | Fibromyalgia | M79.7 | Non-Nociceptive | Fibromyalgia | 21–25 | Female | 160 | 67 | 5 | 4 | 2 | 7 |
| GPA56 | Neck pain | M54.2 | Nociceptive | Spinal/Axial | 76–80 | Female | 144 | 63 | 1 | 3.5 | 2 | 4 |
| GPA57 | Mid and lower back pain | M54.5 | Nociceptive | Spinal/Axial | 21–25 | Female | 175 | 64 | 3 | 2 | 2 | 5 |
| GPA60 | Tendonitis | M77.9 | Nociceptive | Appendicular/Joint | 36–40 | Male | 140 | 69 | 10 | 4 | 3 | 5 |
| GPA61 | Fibromyalgia | M79.7 | Non-Nociceptive | Fibromyalgia | 71–75 | Female | 157 | 65 | 57 | 5 | 3 | 10 |
| GPA62 | Fibromyalgia | M79.7 | Non-Nociceptive | Fibromyalgia | 51–55 | Female | 134 | 62 | 5 | 5 | 4 | 7 |

**Supplemental Table 3.** Statistical reporting by figure panel. For each panel: the quantity plotted and its measure of center and dispersion, the exact number of participants and what that number represents, the statistical model or test with its formula, the multiple-comparison procedure applied, and the exact effect estimates, confidence intervals and p-values, cross-referenced to the corresponding section of the Supplemental Methods. Panels that are descriptive and carry no inferential test are identified as such.

| **Panel** | **Quantity plotted (center ± dispersion)** | **n** | **Statistical model / test** | **Multiplicity** | **Effect estimates and exact p** |
|---|---|---|---|---|---|
| **Fig. 1f** | Mean ± s.e.m. of NRS % change from baseline, days 1–7; day-1 inset shows individual participants | 33 participants (410 participant-day observations) | Linear mixed-effects model, Day continuous: NRS ~ Treatment × Day + Order + (1\|Subject) | Exploratory; nominal p, uncorrected | CM−VPL at day 1 = −13.1% (s.e. 5.0), p = 0.0085; Treatment × Day = +4.05%/day (s.e. 1.39), p = 0.0038 |
| **Fig. 2a** | Mean ± s.e.m. of NRS % change from baseline, days 1–7, CM arm; day-2 and day-3 insets show individual participants | 29 participants (16 nociceptive, 13 non-nociceptive) | Linear mixed-effects model, Day categorical: NRS ~ Subtype × C(Day) + Order + (1\|Subject); day contrasts by delta method | Exploratory; nominal p, uncorrected | day 2 = −32.3% (95% CI −58.0 to −6.7), p = 0.0136; day 3 = −25.5% (95% CI −50.9 to −0.2), p = 0.0485 |
| **Fig. 2b** | Mean ± s.e.m. of NRS % change from baseline, days 1–7, CM arm; day-1 and day-7 insets show individual participants | 30 participants (19 shorter-duration, 11 longer-duration) | Linear mixed-effects model, Day categorical: NRS ~ DurationGroup × C(Day) + Order + (1\|Subject); day contrasts by delta method. Day-averaged effect from the additive model | Exploratory; nominal p, uncorrected | day 1 = −27.3% (95% CI −52.4 to −2.2), p = 0.0329; day 7 = −34.1% (95% CI −60.2 to −7.9), p = 0.0109; day-averaged = −22.0% (s.e. 10.3), p = 0.0331 |
| **Fig. 2d; Supp. Fig. 7b** | Individual-participant mean relative band power change (post − pre), frontal montage | 4 participants (EEG substudy) | Paired two-tailed t-test, CM vs unfocused, per frequency band | Benjamini–Hochberg across the 4 bands | δ (delta): p = 0.0031, p(BH) = 0.0124; θ (theta): p = 0.1957; α (alpha): p = 0.2513; β (beta): p = 0.8294 |
| **Supp. Fig. 2b** | Mean ± s.e.m. of stimulus loudness and feeling ratings; circles show individual participants | 33 participants (86 sessions) | Linear mixed-effects model: Outcome ~ Condition + (1\|Subject), unfocused as reference | Two pre-specified contrasts per outcome; uncorrected | loudness CM p = 0.5488, VPL p = 0.8445; feeling CM p = 0.4514, VPL p = 0.4743 |
| **Supp. Fig. 2c** | Mean ± s.e.m. of within-session VAS change; circles show individual participants | 33 participants (91 sessions) | Linear mixed-effects model: VAS change ~ Condition + (1\|Subject), unfocused as reference | Two pre-specified contrasts; uncorrected | CM vs unfocused = −3.04 (95% CI −9.33 to 3.26), p = 0.3444; VPL p = 0.2957 |
| **Supp. Fig. 2d** | Mean ± s.e.m. of NRS % change from baseline, days 1–7, all three conditions; day-1 and day-7 insets show individual participants | 33 participants (CM 30, VPL 32, unfocused 30) | Linear mixed-effects model per condition, Day categorical, intercept suppressed: NRS ~ 0 + C(Day) + Order + (1\|Subject); each day tested against zero | Benjamini–Hochberg FDR across the 7 days within each condition | CM day 1 = −23.8% (95% CI −36.3 to −11.4), FDR p = 0.0014; VPL day 7 = −18.3% (95% CI −31.2 to −5.5), FDR p = 0.0193; unfocused, no day significant |
| **Supp. Fig. 2d, between-condition** | As above. The contrasts below are between conditions and are not marked on the panel, whose asterisks denote change from baseline within each condition | 33 participants (CM 30, VPL 32, unfocused 30) | Linear mixed-effects model over all three arms with unfocused as reference, Day categorical: NRS ~ Arm × C(Day) + Order + (1\|Subject); day contrasts by delta method. Day-averaged effect from the additive model | Exploratory; nominal p, uncorrected | CM−unfocused day 1 = −20.3% (95% CI −35.2 to −5.3), p = 0.0079; day-averaged = −7.4% (95% CI −13.3 to −1.6), p = 0.0127. VPL−unfocused day 7 = −15.7% (95% CI −31.5 to 0.1), p = 0.0509; day-averaged = −5.9% (95% CI −11.6 to −0.2), p = 0.0413 |
| **Supp. Fig. 4a** | Day-1 NRS % change per participant, arranged by pain subdivision (descriptive dendrogram; no inferential test on the tree) | 30 participants with day-1 CM data | Associated inferential test is the nociceptive change-from-baseline model (Supp. Fig. 2d model, nociceptive subgroup) | Benjamini–Hochberg FDR across the 7 days | nociceptive CM day 2 = −35.7% (95% CI −54.9 to −16.6), FDR p = 0.0025, n = 16 |
| **Supp. Fig. 4b** | Pain duration versus day-1 NRS % change, one point per participant (descriptive scatter) | 30 participants with day-1 CM data | Cutpoint derivation: maximally selected rank statistics across candidate thresholds; permutation null. Group comparison is the Fig. 2b model | Permutation over all thresholds (5000 permutations) | optimum = 26 yr, max \|Z\| = 1.70, permutation p = 0.36 (not significant); Spearman ρ = 0.17, p = 0.37 |
| **Supp. Fig. 5** | NRS % change from baseline, days 1–7, for repeat CM sessions | 4 participants | Descriptive; no inferential test | Not applicable | Not applicable |
| **Supp. Fig. 6** | Grayordinate-wise pre–post within-SCAN connectivity stability (r) | 2 participants | Seed-definition step, explicitly not a confirmatory test of connectivity change | Not applicable | Not applicable |
| **Supp. Figs. 7c–d, 8** | Seed-based Fisher-z connectivity at baseline, day 1 and day 8, with concurrent NRS % change | 2 participants | Descriptive single-participant time courses; no group-level test | Not applicable | Not applicable |

## References

1. Lee, M. C., Wanigasekera, V. & Tracey, I. Imaging opioid analgesia in the human brain and its potential relevance for understanding opioid use in chronic pain. Neuropharmacology 84, 123–130 (2014).

2. Volkow, N. D. & McLellan, A. T. Opioid Abuse in Chronic Pain — Misconceptions and Mitigation Strategies. N. Engl. J. Med. 374, 1253–1263 (2016).

3. Krebs, E. E. et al. Effect of Opioid vs Nonopioid Medications on Pain-Related Function in Patients With Chronic Back Pain or Hip or Knee Osteoarthritis Pain: The SPACE Randomized Clinical Trial. JAMA 319, 872–882 (2018).

4. Gordon, E. M. et al. A somato-cognitive action network alternates with effector regions in motor cortex. Nature 617, 351–359 (2023).

5. Darrow, D., et al. An action networks model for pain reveals cortical neuromodulation targets. PsyArXiv 10.31234/osf.io/u4jky_v1 (2025) doi:10.31234/osf.io/u4jky_v1.

6. Shaheen, N. et al. Deep brain stimulation for chronic pain: a systematic review and meta-analysis. Front. Hum. Neurosci. 17, 1297894 (2023).

7. Abdallat, M. et al. Centromedian–parafascicular and somatosensory thalamic deep brain stimulation for treatment of chronic neuropathic pain: a contemporary series of 40 patients. Biomedicines 9, 731 (2021).

8. Dadgar-Kiani, E. et al. Calibrated simulations for dynamic focusing of ultrasound through the temporal window. *Cell Rep*. Methods 6, 101568 (2026).

9. Hermosillo, R. J. et al. A precision functional atlas of personalized network topography and probabilities. Nat. Neurosci. 27, 1000–1013 (2024).

10. Su, J. H. et al. Thalamus Optimized Multi Atlas Segmentation (THOMAS): fast, fully automated segmentation of thalamic nuclei from structural MRI. Neuroimage 194, 272–282 (2019).

11. Murphy, K. R. et al. Optimized ultrasound neuromodulation for non-invasive control of behavior and physiology. Neuron 112, 3252–3266.e5 (2024).

12. Caulfield, K. A. et al. Focused ultrasound to bilateral thalamic nuclei significantly improves human cognitive attention in a frequency- and intensity-dependent manner. Brain Stimulat. 19, 103171 (2026).

13. Aubry, J.-F. et al. ITRUSST consensus on biophysical safety for transcranial ultrasound stimulation. Brain Stimulat. 18, 1896–1905 (2025).

14. Han, J. et al. The neural correlates of arousal: Ventral posterolateral nucleus-global transient co-activation. Cell Rep. 43, 113633 (2024).

15. Murphy, K. R. et al. A practical guide to transcranial ultrasonic stimulation from the IFCN-endorsed ITRUSST consortium. Clin. Neurophysiol. 171, 192–226 (2025).

16. Bender, R. & Lange, S. Adjusting for multiple testing—when and how? J. Clin. Epidemiol. 54, 343–349 (2001).

17. Treede, R.-D. et al. Chronic pain as a symptom or a disease: the IASP Classification of Chronic Pain for the International Classification of Diseases (ICD-11). Pain 160, 19–27 (2019).

18. Kosek, E. et al. Do we need a third mechanistic descriptor for chronic pain states? Pain 157, 1382–1386 (2016).

19. Fitzcharles, M.-A. et al. Nociplastic pain: towards an understanding of prevalent pain conditions. The Lancet 397, 2098–2110 (2021).

20. Fan, J. M., Tadayon, E., Krystal, A. D. & Murphy, K. R. Toward a transcriptomic framework for ultrasound neuromodulation: A perspective on gene expression and regional brain sensitivity. Imaging Neurosci. 4, IMAG.a.1294 (2026).

21. Gent, T. C., Bandarabadi, M., Herrera, C. G. & Adamantidis, A. R. Thalamic dual control of sleep and wakefulness. Nat. Neurosci. 21, 974–984 (2018).

22. Martin, R. A., Cukiert, A. & Blumenfeld, H. Short-term changes in cortical physiological arousal measured by electroencephalography during thalamic centromedian deep brain stimulation. Epilepsia 62, 2604–2614 (2021).

23. Suresh, S. et al. Case report: Nocturnal low-frequency stimulation of the centromedian thalamic nucleus improves sleep quality and seizure control. Front. Hum. Neurosci. 18, 1392100 (2024).

24. Kucyi, A. et al. Enhanced medial prefrontal-default mode network functional connectivity in chronic pain and its association with pain rumination. J. Neurosci. 34, 3969–3975 (2014).

25. Miscouridou, M., Pineda-Pardo, J. A., Stagg, C. J., Treeby, B. E. & Stanziola, A. Classical and Learned MR to Pseudo-CT Mappings for Accurate Transcranial Ultrasound Simulation. IEEE Trans. Ultrason. Ferroelectr. Freq. Control 69, 2896–2905 (2022).

26. Pinton, G. et al. Attenuation, scattering, and absorption of ultrasound in the skull bone. Med. Phys. 39, 299–307 (2012).

27. Jensen, M. P., Turner, J. A., Romano, J. M. & Fisher, L. D. Comparative reliability and validity of chronic pain intensity measures. Pain 83, 157–162 (1999).

28. Vizioli, L. et al. Lowering the thermal noise barrier in functional brain mapping with magnetic resonance imaging. Nat. Commun. 12, 5181 (2021).

29. Moser, J. et al. Multi-echo acquisition and thermal denoising advances precision functional imaging. Imaging Neurosci. 3, imag_a_00426 (2025).

30. Ramirez, J. S. B. et al. Precision Confidence Mapping: An approach to determining individualized network topography with limited data. *bioRxiv* 10.64898/2026.08.17.744952 (2026) doi:10.64898/2026.08.17.744952.

31. Power, J. D. et al. Methods to detect, characterize, and remove motion artifact in resting state fMRI. NeuroImage 84, 320–341 (2014).

32. Marcus, D. S. et al. Informatics and data mining tools and strategies for the human connectome project. *Front*. Neuroinformatics 5, 4 (2011).

33. Welch, P. The use of fast Fourier transform for the estimation of power spectra: A method based on time averaging over short, modified periodograms. IEEE Trans. Audio Electroacoustics 15, 70–73 (1967).

34. ICH E9 Expert Working Group. Statistical principles for clinical trials. Stat. Med. 18, 1905–1942 (1999).

35. Lausen, B. & Schumacher, M. Maximally Selected Rank Statistics. Biometrics 48, 73–85 (1992).

